# Beyond the regional average: Waiting times for specialised care in Sweden analysed with Simple-Means MAIHDA of published statistics, a nationwide cross-sectional study

**DOI:** 10.64898/2026.12.10.26370168

**Authors:** Johan Öberg, Raquel Perez Vicente, Patrik Midlöv, Juan Merlo

**Affiliations:** Unit for Social Epidemiology, Faculty of Medicine, Lund University, Malmö, Sweden; Department of Health and Medical Care Management, Region Skåne, Malmö, Sweden; Unit for Hand Surgery, Faculty of Medicine, Lund University, Malmö, Sweden; Centre for Primary Health Care Research, Region Skåne, Malmö, Sweden; Family Medicine and Community Medicine, Faculty of Medicine, Lund University, Malmö, Sweden

**Keywords:** Waiting times, Care guarantee, Quality indicators, Health equity, Intersectionality, MAIHDA, Discriminatory accuracy, Open data, Generative artificial intelligence, Sweden

## Abstract

**Background:** Swedish waiting times for specialised care are published as regional shares of contacts completed within the 90 days of the care guarantee. Such averages do not show whether the differences lie between regions, between sex-age groups or in their interaction, or how well these categories identify long waits. We applied Simple-Means multilevel analysis of individual heterogeneity and discriminatory accuracy (S-MAIHDA) to these tables through an AI-assisted analysis hub, with a report sheet for decision makers.

**Methods:** Nationwide cross-sectional study of published statistics of the National Board of Health and Welfare Sweden, July 2025 to July 2026. A long wait was a contact completed after more than 90 days. First visits and treatments were analysed separately in 252 and 250 strata of region, sex and age. Measures included the standardised contextual area under the receiver operating characteristic curve (coAUC*) for the general contextual effect, its crude form (coAUC) for the discriminatory accuracy, and a decomposition of the inequality between strata. In the AI-assisted workflow every number came from a locked results file, and the main analysis was validated in Stata outside it.

**Results:** We analysed 2,665,119 first visits and 924,126 treatments, of which 16.5% and 13.8% were long waits. By region, the shares ranged from 5.3% to 41.9% and from 2.1% to 50.7%. The coAUC* was 65.56% and 67.96%, rated small and moderate. Of the inequality between strata, 91.9% and 74.5% lay between regions, and sex-age patterns specific to each region carried 6.7% and 24.7%. The coAUC was 71.15% and 79.29%, rated moderate and very large. Targeting the strata at or above the national share would miss 23.9% and 11.9% of the long waits.

**Conclusions:** Published tables hold more than regional averages show: The inequality between strata lay mainly between regions, and in treatment the region modified the sex-age differences. S-MAIHDA could be applied in full to such tables, within the limits of masking and published dimensions, and reported to decision makers in a standard report sheet. The AI-assisted workflow gave results that were reproduced exactly and agreed with the Stata validation, and the hub is openly available and developed further.

## Background

Long waiting times are a recurring subject of health policy in most countries of the OECD, and the most common policy against them is a maximum waiting time, set as a target for providers or as a guarantee to patients (1–3). The guarantees differ between countries in their time limits and formulation (3). In Sweden a first care guarantee was introduced in 1992 by agreement between the state and the county councils. An agreement in 2005 set time limits for primary care, for a visit to specialised care and for treatment, and the guarantee became statutory on 1 July 2010 (4). For specialised care the regions are obliged to offer a visit within 90 days and treatment within 90 days of the decision to treat (5, 6).

Swedish health care and public health are followed up through indicators that are published by region and compared between regions, the open comparisons (7, 8). The waiting-time statistics of the National Board of Health and Welfare Sweden (NBHW) are of this kind. They give, for each region and month, the share of care contacts completed within 90 days, also by sex and age (9).

Waiting times are usually reported as the mean or the median wait, or as the number or share of patients who waited longer than a threshold, for the patients treated in a period or for the patients still on the list at a date (2). Evaluations compare these statistics between countries, between regions, providers and specialties within a country, and over time (2, 10). A follow-up of the Swedish guarantee found large differences between the county councils, between the specialties and between the clinics in the share of patients who received care within the limits (10).

Waiting times also raise a question of equity. In several publicly funded systems, patients with more education or higher income wait less, although the rules of allocation recognise only clinical need (11–13). In the Swedish follow-up the differences between women and men were small in most specialties (10).

Averages reported by region, or by sex and age, leave out the intersection, since a table of regional shares beside a table of shares by sex and age cannot show whether a sex-age group fares differently in different regions. They also leave out how much of the variation between contacts the categories capture. A large difference between group averages is compatible with a large overlap of the outcomes within the groups, and a category that separates poorly is a weak basis for directing measures to it (14, 15).

Multilevel analysis of individual heterogeneity and discriminatory accuracy (MAIHDA) addresses these questions (16, 17). The specific contextual effects (SCE) describe the outcome in each context, the general contextual effects (GCE) give the share of the variation between individuals that lies between contexts, and the discriminatory accuracy (DA) gives how well the contexts classify individuals with and without the outcome. The contexts can be intersectional strata, defined by the combination of several dimensions (17, 18). The approach has been applied to Swedish quality indicators of statin dispensation, potentially inappropriate medication, discontinuation of medication for chronic obstructive pulmonary disease and hospital performance (8, 19–21). These applications used individual register data, which requires ethical approval and agreements with the register holders and fixes the analysis at the extract delivered.

Simple-Means MAIHDA (S-MAIHDA) reads the SCE, the GCE and the DA from the observed stratum proportions, with no model (22). Its application to the openly available survey data of the European Social Survey organised the analysis as answers to a set of questions, and proposed these answers to decision makers as more informative than a ranking of countries (23). The present study follows these questions. S-MAIHDA needs, for each stratum, only the number of individuals and the number with the outcome, which is what a published cross-tabulation contains (22). A national table that is already published by region, sex and age could therefore carry the complete analysis, within the limits that its aggregation and its masking of small cells set.

Generative artificial intelligence (AI) has been tested as a means of carrying out such analyses. In an earlier study, a customised large language model performed an analysis of individual heterogeneity and discriminatory accuracy (AIHDA) on simulated data on potentially inappropriate medication (24). It reproduced the results of established statistical software in most iterations and reported its errors with the same confidence as its correct results, so supervision by an experienced epidemiologist remained necessary. In the present study the analysis was run with smaihda-hub, an analysis hub in which an AI agent with code execution runs the published smaihda engine from a specification locked before the analysis, and which writes the answers into a report sheet for decision makers (25). Such a workflow is relevant because it makes the analysis efficient enough to be extended to many indicators and less dependent on individual analysts, which facilitates implementation in a wide range of organisations, although epidemiological supervision cannot be omitted.

The primary aims of this study were (i) to show what the published waiting-time statistics hold beyond the regional average, by describing the share of care contacts completed after more than 90 days across regions and sex-age strata, for first visit and treatment, (ii) to apply S-MAIHDA in full to tables already published and to show what the publication format allows, and (iii) to condense the analysis into a report sheet that decision makers can read. A secondary aim was to describe the AI-assisted workflow of the analysis hub and the controls that its results passed.

## Methods

### Design, setting and data

This nationwide cross-sectional study used published register statistics. Sweden has 21 regions, each responsible for organising and financing specialised care for its population. The data are the completed contacts in the statistical database on waiting times in specialised care of the NBHW, extracted on 17 September 2026 (9). For each region, sex, age group, phase and month the database gives the number of completed care contacts, the number completed after more than 90 days and, separately, the number of contacts completed after more than 90 days in which the patient chose to wait longer. Child and adolescent psychiatry is not part of this database and is published in a separate database (NBHW, personal communication, e-mail of 5 November 2026). The statistics cover care financed by the regions, from public and private providers, and not privately financed care. Each contact is counted in the region that produced the care, not in the region where the person lives (NBHW, personal communication, e-mail of 13 November 2026). The 13 months from July 2025 to July 2026 were pooled, and rows that aggregate over regions, sexes or ages were removed. The first visit and the treatment, the phases of the care guarantee, rest on different provisions and contain different processes, so they were analysed in parallel and never pooled.

The analysis covered completed contacts. Contacts still waiting at the end of a month describe another relevant aspect of access but were outside the scope of this study.

The NBHW took over the database from the Swedish Association of Local Authorities and Regions (SALAR) on 1 July 2025, so the period analysed is the first 13 months of its collection (26). No definitions changed with the transfer, but the reporting did. The regions changed how they send their data, which for some regions changed which data were sent, and some regions updated their extracts when they set up the new reporting. The day of the month on which a region sends its data affects the completeness of its reporting slightly. Södermanland (September 2025), Dalarna (October 2025) and Blekinge (November 2025) were the only regions whose reporting was affected by a change of record system during the period (NBHW, personal communication, e-mail of 5 November 2026). The statistics are preliminary, have passed a cursory quality check and are updated monthly, and each extract shows the data reported at that date (9). Differences in registration and reporting, missing reports and delayed reports can affect comparisons between regions and over time (27). We checked the published tables against their own margins and totals, and the data report of the analysis flags shifts in the monthly level of each region (Additional file 1).

### Outcome

The care guarantee is set out in Chapter 9, sections 1 and 4 of the Health and Medical Services Act (2017:30) (5). Chapter 6, section 1, points 3 and 4 of the Health and Medical Services Ordinance (2017:80) set a limit of 90 days for a visit to specialised care, counted from the issuing of a referral or, where no referral is necessary, from the contact of the person with specialised care, and a limit of 90 days for treatment, counted from the decision to treat (6). The limit is therefore set in law and was not chosen by the analysis.

A case, here called a long wait, was a contact completed more than 90 days after the start of the guarantee period of its phase. The denominator was all completed contacts. The outcome is the complement of the published indicator, which reports the share completed within 90 days. Taking the complement reverses the sign of the differences between shares and leaves the measures based on variance and on rank unchanged. Every share in this paper refers to completion after more than 90 days. The published totals leave out contacts with medically caused waiting, and contacts in which the patient chose to wait longer and waited more than 90 days, which are counted separately (NBHW, personal communication, e-mail of 5 November 2026). The main analysis uses the same totals, and a sensitivity analysis adds the patient-chosen long waits back. For first visits, which had no masked cells, the share of long waits is therefore the exact complement of the published share within 90 days. For treatments, the masked cells are left out of the complete-case analysis, so the complement holds only for the analysed cells.

### Unit of analysis and strata

The unit of analysis was the completed care contact. Care contacts include visits, distance contacts and inpatient episodes, with a record for each contact, and in the treatment phase only the first treatment in a series is counted (28). A person with several contacts contributes each of them, and each contact has its own guarantee period, so the numerator and the denominator count the same units. Sex and the age groups 0–17, 18–34, 35–49, 50–64, 65–79 and 80 years or older define 12 sex-age strata. Crossed with the regions they give 252 area-sociodemographic (A-SD) strata, so that contacts are nested in A-SD strata and these in regions (22). Each stratum enters the analysis through its number of completed contacts and its number of long waits, summed over the months it reported.

### Masked and non-reported cells

The NBHW masks cells with small counts, and further cells so that masked values cannot be derived from the published margins. A cell is also missing when the data of a region and month were missing at the extract (NBHW, personal communication, e-mail of 5 November 2026). In the first-visit phase no cell was masked and 3 region-months were not reported. In the treatment phase 229 stratum-months in 49 region-months were masked and 2 region-months were not reported. The masked cells held 3,059 contacts, 0.33% of the published treatment contacts, obtained as the published regional totals minus the reported strata (Figure 1, Additional file 1).

**Figure 1.**
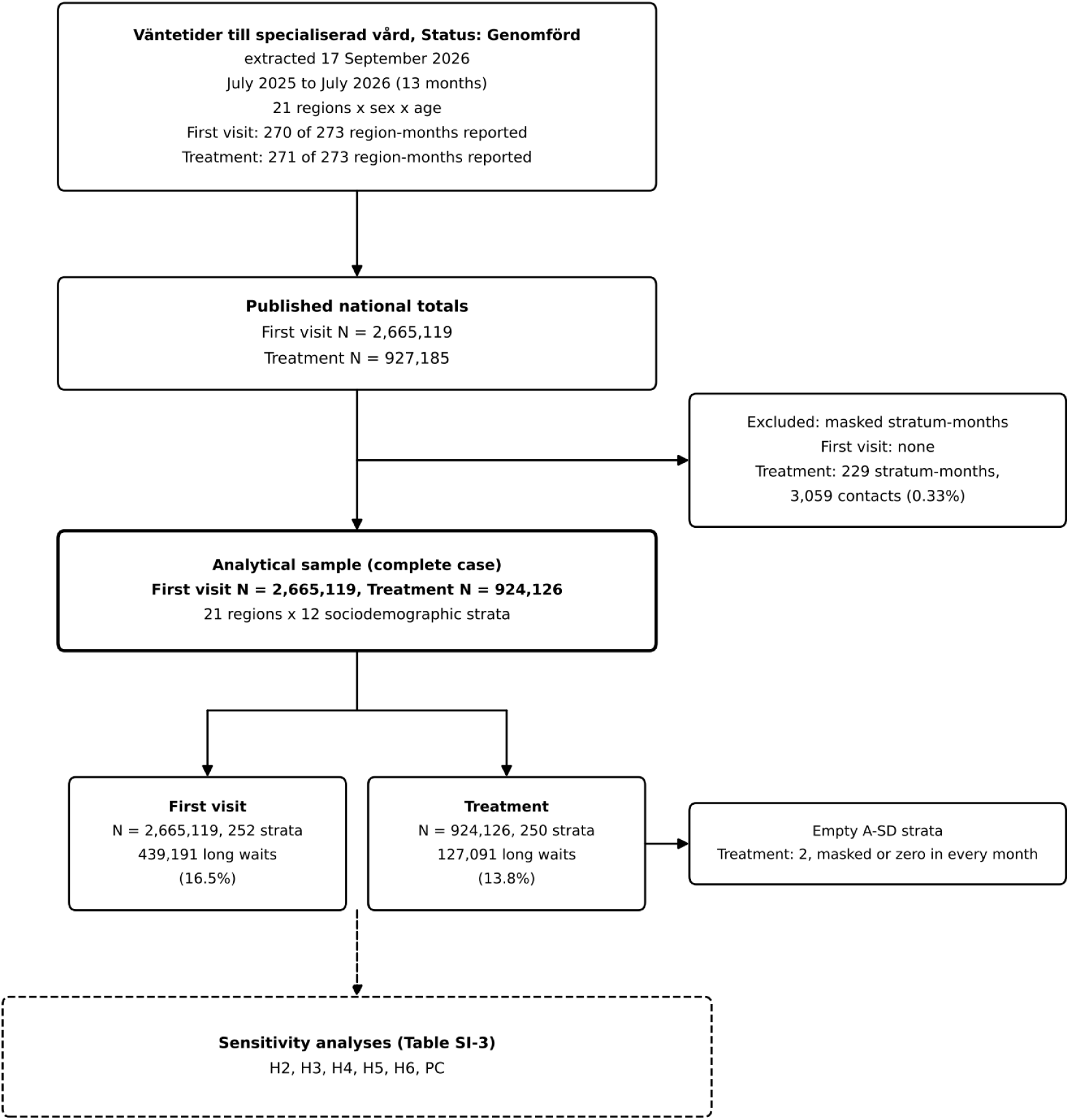
Completed contacts, masked and non-reported cells and strata in the analysis. Flow from the published extract to the analysed A-SD strata for first visit and treatment. Masked cells and region-months not reported were left out (complete case). The dashed box lists the sensitivity analyses H2 to H6 and PC, reported in Additional file 3 (Table SI-3 in the figure).

The main analysis is complete case. A masked or non-reported stratum-month contributes nothing, which assumes that the reported months of a stratum represent its share over the period. The masking falls on the smallest cells, so the cells are not missing completely at random, and the sensitivity analyses bound the consequences. In the treatment phase the strata of women and men aged 0–17 in

Gävleborg were masked in most months and zero in the rest. They are left out, which leaves 250 A-SD strata, and are not entered as strata with a share of zero.

### Analysis

We applied S-MAIHDA as in its application to the European Social Survey (ESS), with the region in the place of the country, and answered the same questions, Q1 to Q6 (22, 23). The specific contextual effects (SCE) answer Q1 and Q2, the general contextual effects (GCE) Q3 and Q4, and the discriminatory accuracy (DA) Q5 and Q6. The formulas are given in the S-MAIHDA preprint and in Additional file 2.

Crude measures count every contact, so that each region and stratum is weighted by its number of contacts and the measures describe the population of contacts as it is. Standardised measures, marked with an asterisk, give every stratum the same size and so describe the contexts themselves. Corrected measures remove the binomial noise of the stratum proportions.

### Specific contextual effects (Q1 and Q2)

The crude shares of the regions, of the sex-age strata pooled across regions and of the A-SD strata, each with a Wilson 95% confidence interval, describe the burden as it is. The region EAR, the Equivalent Average Rate, is the plain mean of the stratum proportions of a region, the share the region would have if its sex-age strata were of equal size (22, 29). The reference p* is the plain mean of all stratum proportions, and the region ARD* is the absolute risk difference (ARD) between the region EAR and p*. The stratum ARD (Δ) is the difference between the share of an A-SD stratum and the EAR of its region. Its mean over the regions is the shared stratum ARD component (δ) of the sex-age stratum, and the rest is the stratum ARD modification component (γ), the observed share minus the expected share, which is the EAR of the region plus δ. Every observed stratum share is thus the exact sum of p*, the region ARD*, δ and γ. Q1 compares the crude shares, the region EAR, the region ARD* and the shared stratum ARD components. Q2 reads the stratum ARD modification components and names the sex-age stratum with the largest mean squared component. A stratum whose expected share lies below zero is at the floor of the scale. Additional file 2 counts the components that lie more than 1.96 binomial standard errors from zero, against 5% of the strata expected by chance.

### General contextual effects (Q3 and Q4)

The variance partition coefficient on the probability scale, VPC*, is the share of the variance of the outcome that lies between the contexts, standardised and corrected. The standardised contextual area under the receiver operating characteristic (ROC) curve, coAUC*, reads the same general contextual effect on a rank scale that barely depends on the prevalence. The coAUC*EAR represents each region by its EAR, so that its difference from the coAUC* of the region is the part of its general contextual effect that comes from composition. The variance between the A-SD strata, referred to as the inequality between the strata, splits into the contextual clustering of inequalities (CCI), carried by the region ARD*, the additive shared gradient (G), carried by the shared stratum ARD components, and the contextual modification of inequalities (CMI), carried by the stratum ARD modification components. The shares are corrected for binomial noise and sum to 100%.

### Discriminatory accuracy (Q5 and Q6)

The crude contextual area under the ROC curve, coAUC, is the probability that a randomly chosen long wait belongs to a context with a higher observed share than a randomly chosen contact completed within 90 days. For Q6, the strata at or above the national crude share were classified as high risk. We report the sensitivity, the specificity and the positive predictive value, the false positives (contacts completed within 90 days in high-risk strata) and the false negatives (long waits outside the high-risk strata). The false negatives correspond to the observation of Rose that many people at a small risk may give rise to more cases than the few at a high risk (30).

The coAUC* and the coAUC were rated with the categorisation of Merlo, Wagner and Leckie as used in the S-MAIHDA preprint, an approximate guide (Table 1) (22, 31). The VPC* was not rated, since it has a direct reading on the probability scale.

**Table 1.** Categorisation of the VPC on the latent scale and of the coAUC* and the coAUC.

| **VPC, latent scale (%)** | **coAUC\* or coAUC (%)** | **Contextual structuring** |
|---|---|---|
| 0 to 1 | 50 to 55 | Absent |
| 1 to 5 | 55 to 61 | Very small |
| 5 to 10 | 61 to 66 | Small |
| 10 to 20 | 66 to 72 | Moderate |
| 20 to 30 | 72 to 77 | Large |
| 30 to 100 | 77 to 100 | Very large |

As given in the S-MAIHDA preprint (22), based on Merlo, Wagner and Leckie (31). The bands are an approximate guide, not thresholds. They were proposed for the VPC on the latent scale of a multilevel logistic model and for the equivalent area under the ROC curve. Here they rate the general contextual effect through the coAUC\* and the discriminatory accuracy through the coAUC. VPC: Variance partition coefficient. coAUC\*: Standardised contextual area under the ROC curve. coAUC: Crude contextual area under the ROC curve. ROC: Receiver operating characteristic.

### Uncertainty

The summary measures are reported with 95% intervals from a bootstrap that resamples contacts within each stratum (22). The EAR and the classification measures are point estimates.

### Sensitivity analyses and random effects

A sensitivity analysis (PC) added the patient-chosen long waits to the case and the denominator, as if patient choice did not exempt a contact from the guarantee. In the treatment phase, the handlings H2 to H6 replaced the complete-case assumption (H1). H2 allocated the masked contacts to the cells by iterative proportional fitting to the published margins, H3 and H4 placed the masked long waits first in the masked strata of lowest or highest share, H5 excluded the region-months with masked or missing cells and H6 the regions with masked cells. The intervals were also computed with a cluster bootstrap that resamples whole regions, which treats the regions as exchangeable (22) (Additional file 3).

Binomial random-intercept models for the A-SD strata and for the regions, fitted to the same stratum tables, show what a random-effects model would change in the stratum shares, in the VPC and in the classification (Additional file 4). The VPC of these models was placed on the probability scale by simulation (22).

### Report sheet

A report sheet for decision makers (Additional file 5) condenses the answers to Q1 to Q6 for each phase in a standard form. A program writes every answer from the locked results file with fixed rules.

### AI-assisted workflow

The results were first produced with an analysis package built for this study (v1.9.1, with smaihda v1.9.0). We validated the main analysis of both phases in Stata on 20 October 2026, outside the AI-assisted workflow and without the Python engine. We rebuilt the stratum tables from the published extract with separately written Stata code, and they were identical to those of the analysis. The smaihda command for Stata of the same release (v1.9.0) then gave the same estimates at the printed precision, with interval limits within Monte Carlo error. The validation thus covers the handling of the data and the computation in a second implementation of smaihda. The implementations of smaihda in Stata, Python and R, and the checks between them, are reported in the S-MAIHDA preprint (22). The work with the package led to the idea of an analysis hub that could be applied to other indicators and data sources. We therefore developed smaihda-hub as a more general tool and used the present analysis as its pilot.

The analysis was run with smaihda-hub v1.6.0, an analysis hub for S-MAIHDA of published statistics and open survey data (25). We set out the design and the analytical choices in a request, from which an AI agent with code execution wrote a specification that was locked before the analysis. The hub builds the stratum tables from the published extract and checks them, runs the published smaihda engine v1.10.0 in Python with its R twin as a check, and writes every number of its reports from a locked results file through a key. A program checks each report against that file, and the analysis log records every step, decision and check with its source (see Availability of data and materials). Every number of this paper was traced to its key in the same file and checked at the printed precision. The tests of the hub reproduce the published output of the ESS application (23), and in this analysis the Python engine and its R twin gave the same point estimates to 8 decimals. The hub reproduced the results of the package. Every simple-means estimate, interval limit and array was identical, and so were the estimates of the random-effects models. The hub and the package run versions of the same engine, so the reproduction is not an independent validation.

The AI agent ran on large language models with code execution (Claude Opus 5.5 and Claude Fable 5.2, Anthropic). Under human direction and supervision, it created the analysis hub, ran the analysis with the hub, produced the report sheet and drafted the manuscript. The authors specified the design, took every analytical decision, reviewed every output and take full responsibility for the content.

### Software

The hub, smaihda-hub v1.6.0 (25), ran the engine smaihda v1.10.0 (22, 32) in Python 3.13.18 with numpy 2.5.3 and R 4.3.3. The random-effects models used lme4 1.1.35.1 (33). The first analysis package (v1.9.1) used smaihda v1.9.0 (34), and the validation used its smaihda command for Stata. The locked specification, the stratum tables, the locked results file and the Stata validation kit are deposited with the data (see Availability of data and materials).

## Results

### Study population

Between July 2025 and July 2026, 2,665,119 first visits and 924,126 treatments were completed in the analysed strata. Of these, 439,191 (16.5%) and 127,091 (13.8%) were long waits (Figure 1, Table 2). The first-visit analysis included 252 A-SD strata and the treatment analysis 250. The median stratum held 4,892 first visits and 1,159 treatments, and the smallest held 1,309 and 18. The count of treatment strata with fewer than 30 contacts was 3.

**Table 2.** Completed contacts and long waits by region and phase.

| **Region** | **First visit, contacts** | **First visit, long waits (%)** | **Treatment, contacts** | **Treatment, long waits (%)** |
|---|---|---|---|---|
| Blekinge | 36,577 | 25.7 | 12,362 | 27.8 |
| Dalarna | 61,354 | 28.4 | 18,304 | 24.9 |
| Gotland | 27,229 | 12.6 | 3,691 | 20.0 |
| Gävleborg | 63,122 | 32.4 | 3,370 | 30.7 |
| Halland | 71,663 | 14.3 | 11,441 | 27.6 |
| Jämtland Härjedalen | 34,856 | 28.6 | 9,760 | 38.5 |
| Jönköping | 69,791 | 11.7 | 26,011 | 9.3 |
| Kalmar | 51,642 | 16.4 | 19,347 | 19.1 |
| Kronoberg | 31,853 | 13.0 | 13,428 | 12.6 |
| Norrbotten | 45,242 | 35.3 | 7,949 | 42.7 |
| Skåne | 280,854 | 20.9 | 83,538 | 23.5 |
| Stockholm | 903,613 | 5.3 | 421,682 | 2.1 |
| Södermanland | 60,086 | 24.1 | 11,696 | 31.0 |
| Uppsala | 126,205 | 16.5 | 19,908 | 19.5 |
| Värmland | 49,243 | 31.7 | 20,677 | 38.7 |
| Västerbotten | 64,871 | 41.9 | 7,949 | 50.7 |
| Västernorrland | 58,973 | 31.6 | 12,576 | 20.8 |
| Västmanland | 74,127 | 17.1 | 39,395 | 10.0 |
| Västra Götaland | 385,079 | 17.9 | 134,664 | 22.3 |
| Örebro | 72,001 | 34.5 | 10,729 | 42.4 |
| Östergötland | 96,738 | 23.0 | 35,649 | 27.8 |
| **All regions** | 2,665,119 | 16.5 | 924,126 | 13.8 |

Long wait: Contact completed after more than 90 days. Regions in Swedish alphabetical order. Masked cells and region-months not reported are left out (complete case). The sex and age composition of the regions is given in Additional file 1.

### Q1. How much do the averages differ between regions and between strata?

The crude share of long waits ranged between regions from 5.3% in Stockholm to 41.9% in Västerbotten for first visits and from 2.1% in Stockholm to 50.7% in Västerbotten for treatment (Table 2, Figure 2). The sex-age strata pooled across regions ranged from 13.4% (women aged 18–34) to 18.1% (women aged 65–79) for first visits and from 12.2% (men aged 80 and over) to 17.1% (men aged 0–17) for treatment. The A-SD strata with at least 30 contacts ranged from 4.0% (women aged 35–49 in Stockholm) to 46.2% (women aged 65–79 in Västerbotten) for first visits and from 1.5% (women aged 0–17 in Stockholm) to 54.1% (men aged 18–34 in Örebro) for treatment.

**Figure 2.**
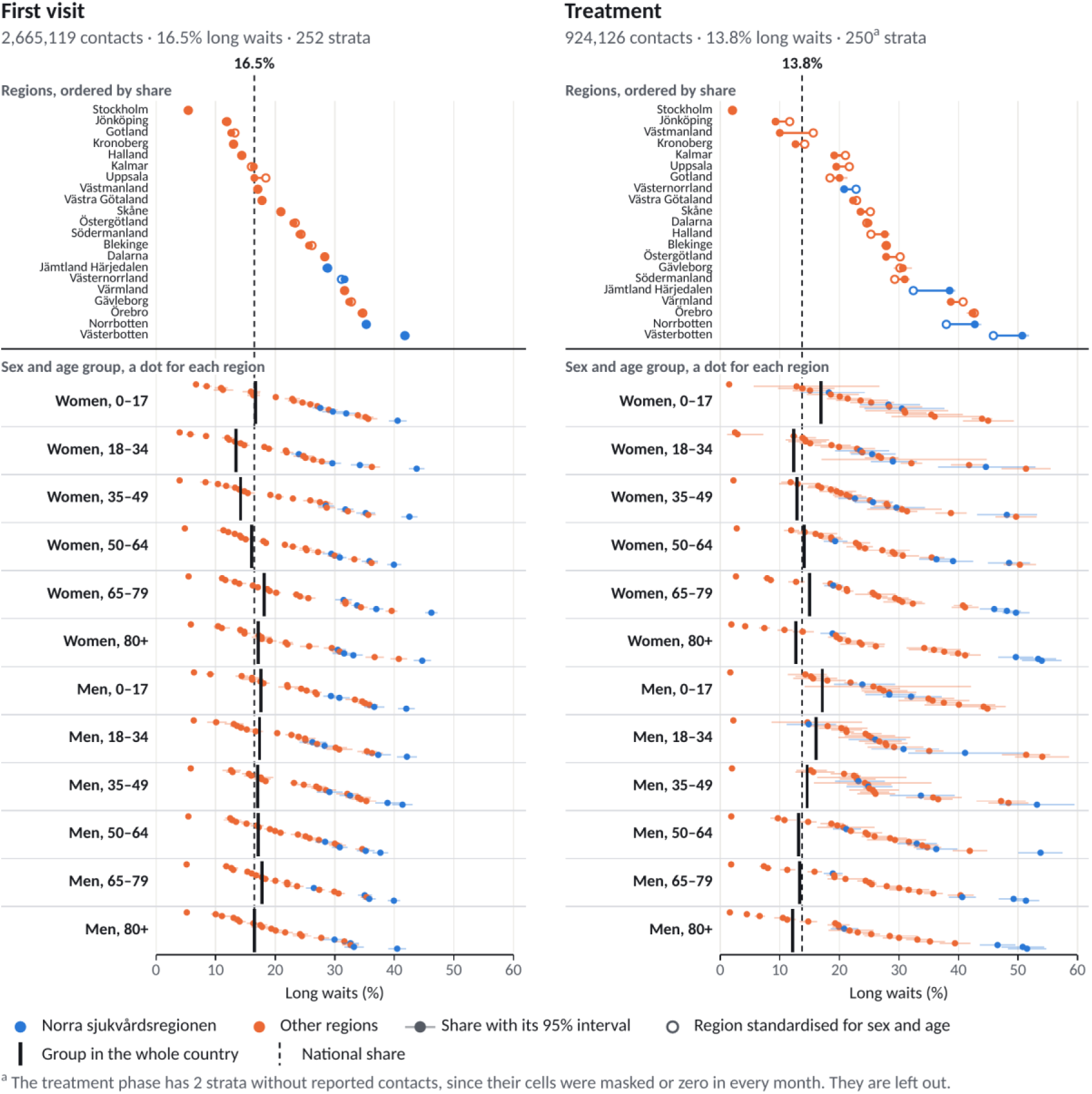
Share of long waits by region and by area-sociodemographic stratum, both phases. Top band of each panel: The regions ordered by their crude share, with its Wilson 95% confidence interval (filled dot), and the share standardised for sex and age, the EAR (open dot). Lower bands: The share of long waits in each sex-age stratum, a dot for each region with its Wilson 95% confidence interval, for strata with at least 30 contacts. The black tick marks the share of the sex-age stratum in all regions pooled, and the dashed line the national share. Blue marks the regions of Norra sjukvårdsregionen (the northern healthcare region), which tended to have higher shares of long waits than the other regions, and orange the other regions. Both panels share the horizontal axis.

For first visits the EAR of a region was higher than its crude share in 14 regions and lower in 7, with differences from −0.5 percentage points (Västernorrland) to +1.9 (Uppsala). For treatment it was higher in 12 and lower in 9, with differences from −6.1 (Jämtland Härjedalen) to +5.6 (Västmanland). The EAR ranged from 5.4% (Stockholm) to 41.8% (Västerbotten) for first visits and from 2.1% (Stockholm) to 45.9% (Västerbotten) for treatment (Figure 2). The national reference p* was 23.2% and 25.8%. The region ARD*, the EAR minus p*, ranged from −17.7 to +18.6 percentage points for first visits and from −23.7 to +20.1 for treatment (Table 3). The shared stratum ARD components ranged from −2.3 (women aged 18–34) to +1.8 percentage points (men aged 35–49) for first visits and from −2.5 (women aged 18–34) to +1.6 (men aged 35–49) for treatment.

**Table 3.** Summary measures of Simple-Means MAIHDA for first visit and treatment.

| **Measure** | **First visit** | **Treatment** |
|---|---|---|
| Share of long waits, all contacts (%) | 16.5 | 13.8 |
| *Specific contextual effects (Q1, Q2)* |  |  |
| National reference p* (%) | 23.2 | 25.8 |
| Region ARD*, range (percentage points) | −17.7 to +18.6 | −23.7 to +20.1 |
| Shared stratum ARD component, range (percentage points) | −2.3 to +1.8 | −2.5 to +1.6 |
| *General contextual effects (Q3, Q4)* |  |  |
| VPC*, A-SD strata (%) | 5.21 (5.14 to 5.29) | 7.62 (7.34 to 7.91) |
| VPC*, region (%) | 4.79 (4.72 to 4.87) | 5.68 (5.38 to 6.00) |
| coAUC*, A-SD strata (%) | 65.56 (65.45 to 65.68), small | 67.96 (67.64 to 68.28), moderate |
| coAUC*, region (%) | 65.01 (64.90 to 65.13), small | 67.53 (67.31 to 67.76), moderate |
| coAUC*EAR, region (%) | 64.80 (64.69 to 64.92), small | 65.15 (64.76 to 65.55), small |
| CCI (%) | 91.9 (91.4 to 92.3) | 74.5 (70.9 to 77.6) |
| G (%) | 1.4 (1.2 to 1.6) | 0.8 (0.4 to 1.3) |
| CMI (%) | 6.7 (6.3 to 7.1) | 24.7 (21.6 to 28.3) |
| *Discriminatory accuracy (Q5, Q6)* |  |  |
| coAUC, A-SD strata (%) | 71.15 (71.07 to 71.23), moderate | 79.29 (79.17 to 79.40), very large |
| coAUC, region (%) | 70.18 (70.10 to 70.25), moderate | 77.87 (77.76 to 77.98), very large |
| High-risk strata (n) | 176 | 217 |
| Contacts in high-risk strata (%) | 49.9 | 46.6 |
| Sensitivity (%) | 76.1 | 88.1 |
| Specificity (%) | 55.2 | 60.0 |
| Positive predictive value (%) | 25.1 | 26.0 |
| False positives (% of contacts within 90 days) | 44.8 | 40.0 |
| False negatives (% of long waits) | 23.9 | 11.9 |

Long wait: Contact completed after more than 90 days. 95% confidence intervals in parentheses, from the within-context bootstrap with 2,000 replicates. p\*: Plain mean of the stratum proportions. ARD: Absolute risk difference. Region ARD\*: Region EAR minus p\*. Shared stratum ARD component: The mean over the regions of the difference between a sex-age stratum and the EAR of its region. VPC\*: Variance partition coefficient on the probability scale, with every stratum given the same size and corrected for binomial noise. coAUC\*: Contextual area under the ROC curve with every context given the same size. coAUC\*EAR: The same for regions ranked by their composition-standardised share (EAR). coAUC: Contextual area under the ROC curve with the strata at their observed sizes. CCI, G and CMI: Contextual clustering of inequalities, additive shared gradient and contextual modification of inequalities, which sum to 100%. Bands of the coAUC\* and the coAUC from the categorisation of Merlo, Wagner and Leckie (Table 1) (31). High-risk strata: Strata at or above the share of long waits among all contacts. False positives: Contacts completed within 90 days in high-risk strata. Classification measures are point estimates.

### Q2. Do the regions only shift the share of long waits, or do they also change the sex-age differences?

For first visits the mean squared stratum ARD modification component was largest among women aged 18–34. In strata with at least 30 contacts, their largest components were −7.7 percentage points in Uppsala and −7.3 in Örebro. For treatment it was largest among men aged 0–17, whose largest components in strata with at least 30 contacts were +18.4 in Skåne and −12.3 in Halland. Among women aged 0–17, the same age group of the other sex, the largest were +18.7 in Skåne and −14.2 in Jämtland Härjedalen. The count of strata with an expected share below zero (floor effect) was 0 for first visits and 1 for treatment. This stratum carried 0.1% of the variance of the stratum ARD modification components of the treatment phase. The share of the inequality between strata that these components carry, the CMI, is given under Q4. Additional file 2 shows the stratum ARD and its components for every stratum, and the count of components beyond 1.96 standard errors.

### Q3. How much of the heterogeneity between contacts is structured by the region and the A-SD strata?

The A-SD strata accounted for 5.21% (95% CI 5.14 to 5.29) of the variance of the outcome among first visits and 7.62% (7.34 to 7.91) among treatments (VPC*), and the region alone for 4.79% (4.72 to 4.87) and 5.68% (5.38 to 6.00) (Table 3). The coAUC* of the A-SD strata was 65.56% (65.45 to 65.68) for first visits, rated small, and 67.96% (67.64 to 68.28) for treatment, rated moderate. For the region alone it was 65.01% (64.90 to 65.13), rated small, and 67.53% (67.31 to 67.76), rated moderate. The coAUC*EAR, with the sex-age composition of the regions also standardised, was 64.80% (64.69 to 64.92) for first visits, rated small, and 65.15% (64.76 to 65.55) for treatment, rated small. The part of the general contextual effect of the region that came from composition, the coAUC* of the region minus the coAUC*EAR, was 0.21 percentage points for first visits and 2.38 for treatment.

### Q4. Where does the inequality between the strata lie?

Of the inequality between the A-SD strata, 91.9% (95% CI 91.4 to 92.3) lay between regions (CCI) for first visits and 74.5% (70.9 to 77.6) for treatment. The shared stratum ARD components carried 1.4% (1.2 to 1.6) and 0.8% (0.4 to 1.3) (G), and the stratum ARD modification components 6.7% (6.3 to 7.1) and 24.7% (21.6 to 28.3) (CMI).

### Q5. How well are long waits classified by the region and the A-SD strata?

The coAUC of the A-SD strata was 71.15% (95% CI 71.07 to 71.23) for first visits, rated moderate, and 79.29% (79.17 to 79.40) for treatment, rated very large. For the region alone it was 70.18% (70.10 to 70.25), rated moderate, and 77.87% (77.76 to 77.98), rated very large, so that sex and age added 0.97 and 1.42 percentage points to the region (Table 3). The coAUC* minus the coAUC of the A-SD strata was −5.58 percentage points for first visits and −11.33 for treatment.

### Q6. What would be reached, and what would be left out, by a strategy directed at the high-risk strata?

With the national share of long waits as threshold, 176 of 252 first-visit strata and 217 of 250 treatment strata were classified as high risk. These strata held 49.9% and 46.6% of the contacts. They also held 76.1% and 88.1% of the long waits, the sensitivity, with a specificity of 55.2% and 60.0% and a positive predictive value of 25.1% and 26.0% (Table 3). The false positives, the contacts completed within 90 days in high-risk strata, were 44.8% of all contacts completed within 90 days for first visits (996,791 of 2,225,928) and 40.0% for treatment (319,070 of 797,035). The false negatives, the long waits outside the high-risk strata, were 23.9% of all long waits for first visits (104,761 of 439,191) and 11.9% for treatment (15,105 of 127,091).

### Sensitivity analyses and random effects

Adding the patient-chosen long waits to the case and the denominator (PC) changed the national share of long waits from 16.5% to 18.3% for first visits and from 13.8% to 15.5% for treatments. It changed the VPC* of the A-SD strata by −0.83 and −0.76 percentage points, the coAUC by −1.68 and −0.61 and the CCI by −2.2 and −2.9 (Additional file 3).

In the treatment phase, H2, H5 and H6 changed the VPC* of the A-SD strata by +0.24, −0.49 and −0.50 percentage points, the coAUC by −0.01, −0.29 and −0.30 and the CCI by +3.3, −1.3 and −1.7. The extreme allocations H3 and H4 changed the VPC* of the A-SD strata by +2.88 and +1.73 percentage points, the coAUC by −0.02 and +0.05, the CCI by −7.9 and −16.1 and the CMI by +6.0 and +15.5. The cluster bootstrap over regions gave the CCI the intervals 91.9% (95% CI 84.4 to 95.3) and 74.5% (55.0 to 84.6), wider than those of Table 3.

The range of the stratum shares predicted by the random-effects model was 99.9% of the range of the observed shares for first visits and 99.3% for treatment. The largest attenuation of a stratum share was 0.17 percentage points, in a stratum of 1,309 first visits, and 2.94, in a stratum of 18 treatments. The VPC of the model on the probability scale was 6.3% and 11.6%, and its sensitivity at the national share 76.15% and 88.12%, against 76.15% and 88.11% for the observed shares (Additional file 4).

### Report sheet

The report sheet (Additional file 5) shows the coAUC* and the coAUC of both phases on the band scale and the shares by region and A-SD stratum, and answers Q1 to Q6 in plain words with the measure behind each answer.

## Discussion

### Main findings

The published statistics compare the regions by a single share each, the share of contacts completed within the limit of the guarantee. Read with S-MAIHDA, the same tables show how far this regional benchmark describes the waits and where it falls short. In both phases the inequality between the A-SD strata lay mainly between regions, with a CCI of 91.9% for first visits and 74.5% for treatment, so the regional share captured most of that inequality. For treatment the region also modified the sex-age differences, with a CMI of 24.7% against 6.7% for first visits, so the same sex-age group could wait differently in different regions, which a regional share cannot show. The general contextual effect of the A-SD strata was rated small for first visits and moderate for treatment by the coAUC*, so most of the variation in waiting lay between contacts within the same stratum, a variation that no average of the strata describes. The coAUC rated the discriminatory accuracy moderate for first visits and very large for treatment, above the ratings of the coAUC*, and a strategy directed at the high-risk strata would still leave part of the long waits out. Beyond the regional average, the analysis thus adds the location of the inequality, the sex-age differences that vary between regions, the size of the contextual effect on individual contacts and the long waits that a targeted strategy would leave out.

### Comparison with earlier studies

In the earlier follow-up of the guarantee, compliance was higher in county councils with more visits and operations per physician and year, with more physicians and hospital beds, and with more care bought from other county councils (10). A review of the Swedish health system related the regional variation in waiting times to efficiency and resources, and also to population needs and to regional and local priorities (35). Waiting times also vary within other publicly funded systems. In New South Wales most of the geographical variation in waiting for elective surgery could not be attributed to clinical need (36). In Italy, where each region sets its own organisational and regulatory arrangements, waiting times showed high variability between regions (37). In Denmark the differences in waiting by income and education, found for only a few procedures, were explained mostly by geographical and institutional factors across hospitals (38). The present results are consistent with these studies, in that the inequality between the A-SD strata lay mainly between regions.

In the same follow-up, in the age groups where women more often than men had their visit or operation within the limit, the difference followed largely from the short waits in gynaecology, a large part of the specialised care of women at those ages. A difference between boys and girls in the youngest age group remained for operations when gynaecology was set aside (10). In the present study the shared stratum ARD components, the sex-age differences common to all regions, carried a small part of the inequality between the strata (G), which is consistent with the small differences between women and men in that follow-up. The published tables do not give the specialty, so a stratum ARD modification component, such as those of the treatments of children in Skåne, cannot be divided into a difference in the mix of specialties and a difference in waiting within a specialty.

Earlier analyses of individual heterogeneity and discriminatory accuracy of Swedish quality indicators of medication found that the regional differences had absent or very small discriminatory accuracy (8, 21). For long waits the region alone separated the contacts with and without the outcome to a larger extent (Q5). The studies of waiting times cited above compared waits between areas, hospitals or groups. The S-MAIHDA reading adds the general contextual effect and the discriminatory accuracy of the regions and locates the inequality in the intersection of region, sex and age.

### The regional average and the S-MAIHDA reading

The published indicator compares the regions by their share of contacts completed within 90 days. For first visits standardisation for sex and age changed the regional shares little, so a ranking by this share describes regional levels that the sex-age composition of the regions does not explain. For treatment the general contextual effect of the region was rated moderate by the coAUC* of the region and small by the coAUC*EAR, with the composition standardised, so part of the regional differences in treatment came from the sex-age composition of the regions. A ranking shows neither where the inequality lies nor how well the region separates the contacts with long waits from the other contacts.

In the treatment phase the sex-age pattern differed between regions. In Skåne, for example, the share of long waits among the treatments of children aged 0–17 lay 18.4 percentage points above the expected share for boys and 18.7 for girls, the expected share being the region EAR plus the shared stratum ARD component. A table of regional averages and a table of sex-age averages, published side by side, cannot show such a pattern, since each averages over the other dimension (15, 39).

The coAUC counts contacts, so it depends on how the contacts are distributed across the contexts. Stockholm had the lowest share of long waits and completed the largest number of contacts in both phases (Table 2). Many of the contacts completed within 90 days therefore lay in the region with the lowest share, which raises the probability that a long wait belongs to a context with a higher share than a contact completed within 90 days. The coAUC* gives every stratum the same size and rates the contextual boundaries themselves (22). Read together, the discriminatory accuracy of the context came in part from the concentration of contacts in Stockholm, in both phases.

### Meaning for decision makers

The regions organise specialised care and are obliged to offer the care guarantee (5). The inequality between the strata lay mainly between regions, the level that organises the care. The guarantee is owed by the region where the person lives, whereas the statistics count each contact in the region that produced the care, so a regional share also includes care given to residents of other regions. For treatment the stratum ARD modification components show that the same sex-age group can wait differently in different regions, and they point to care pathways that a region may need to examine, such as the treatment of children in Skåne. The tables do not show why.

Q6 quantifies the long waits that a strategy directed at the high-risk strata would leave out, the burden on which Rose based the case for population strategies (30). Such a strategy would reach most of the long waits and leave out 23.9% of them for first visits and 11.9% for treatment. Most of the contacts it would reach were completed within 90 days, as the positive predictive values of 25.1% and 26.0% show. The guarantee applies to every patient, so the long waits outside the high-risk strata require measures that reach all strata, in addition to measures directed at the regions and strata with the highest shares.

The analysis uses more measures than a ranking of averages, and the report sheet (Additional file 5) presents them to decision makers in a standard form. It shows the coAUC* and the coAUC on a scale from absent to very large and the shares by region and stratum, and it answers each of Q1 to Q6 in plain words with the measure behind the answer. A program of the hub writes the sheet from the locked results file with fixed rules so a sheet of the same form can be produced when the tables are updated and for other published indicators (25).

Commenting on a proposal from a government inquiry for shorter limits (40), the Swedish Society of Medicine argued that time limits set by policy risk placing medical need second, that patients with large medical needs may be displaced and that planned follow-up visits are not covered (41). The share of long waits follows the construction of the guarantee. It does not separate contacts by medical priority, and follow-up visits are not part of it. The analysis describes where long waits occur under the present limits and does not evaluate the guarantee as an instrument.

### Published tables as the data source

The complete analysis ran on tables that the NBHW already publishes, with no request for register data, and it can be repeated with each update. The earlier applications of MAIHDA to Swedish quality indicators each rested on an extract of individual register data (8, 19–21).

The publication format sets what such an analysis can show. Under every handling of the masked treatment cells the coAUC changed little and the CCI remained larger than the CMI. The VPC* of the A-SD strata and the split of the treatment inequality between CCI and CMI depend on how the masked long waits are distributed (Additional file 3). Both give every stratum the same size, so the masked strata, which are small, weigh as much as the large ones. The tables cross region with sex and age only, so the socioeconomic gradients in waiting times reported from other publicly funded systems cannot be examined (11–13). Each further dimension in a published table would make the cells smaller and increase the masking. Socioeconomic position could in principle be added in a research database that links the waiting-time register to other registers at the individual level, as in the earlier applications of MAIHDA to register data, but such an analysis falls outside an approach based on published aggregated statistics.

The tables have passed the disclosure control of the NBHW, and the study requested no data. The method requires only a table of counts by stratum. Whether a table aggregated from register data may be released is decided by the data controller, and that decision is separate from the method.

### The AI-assisted workflow

In the earlier study a large language model wrote code from instructions in free text, and its results varied between iterations (24). In the hub the AI agent prepares the specification from the request, runs the programs and reports, and it computes no reported measure. The estimates come from the published smaihda engine with a fixed seed, so every execution gives the same numbers from the same tables. Every number was read from the locked results file through its key, which removes manual transcription as a source of error, and a program checked the reports against that file. The hub reproduced the first analysis package exactly, and the validation in Stata, run outside the workflow, agreed for the main analysis. With these controls in place, the workflow delivered the complete analysis, with its reports and its report sheet, from the published extract.

The hub is openly available with its documentation and its tests, and it is developed further in versioned releases (25). A gap found in an analysis is recorded as an issue and corrected in a later release, and each release must reproduce its reference cases, among them the main analysis of the present study, in tests that run without AI. The checks of the numbers were written within the same workflow as the analysis. Reliability across repeated sessions of the agent was not evaluated systematically, however various iterations provide the same results. The hub accepts only published aggregated statistics and openly available survey data, so use with register data is outside its scope.

### Strengths and limitations

The study covers all regions and the completed contacts reported over 13 months, with an outcome defined in law, and analyses both phases of the care guarantee with the same stratification. The random-effects model changed the stratum shares by at most 2.94 percentage points, in a stratum of 18 treatments, and left the classification practically unchanged (Additional file 4).

Only completed contacts were analysed. The order in which a clinic works through its queue moves a measure of completed contacts. Treating the longest waits first completes more long waits and raises the share. Treating recent referrals first lowers the share and leaves the long waits in the queue, outside the measure. The direction of the resulting selection depends on how each queue developed over the period and on the order of prioritisation, and it cannot be determined from these data. An extract of the contacts still waiting, by region and month, would show how the queues developed.

A long wait does not by itself indicate inequity. Patients are prioritised by medical need (2, 5), so part of the variation in waiting reflects prioritisation, and the tables do not separate a long wait for a condition of low priority from a long wait for an urgent condition. All specialties were analysed together. This suits a general application of the method, but the share of contacts completed within the limit differs between specialties (10), so a clinical reading requires descriptions of the waits within each medical field. The unit of analysis is the contact, and the correlation between contacts of the same person is not modelled, which can make the intervals too narrow. The regions were treated as the complete set. A cluster bootstrap that treats them as exchangeable gave wider intervals, but in both phases most of the inequality between the strata still lay between regions (Additional file 3). The 13 months were pooled, so the analysis describes the period as a whole, with no information on trend or seasonal variation.

The shares rest on how each region registers referrals, decisions to treat and completed contacts. An evaluation of the database under its previous holder found gaps in coverage and shortcomings in quality assurance (35). Whether the reported contacts are complete against the care given cannot be judged from published tables, since the checks compare the tables only with their own margins.

Changes in reporting and record systems can move the share of a region, and the extract shows incomplete or missing months around the changes in Södermanland and Blekinge (Additional file 1). The published totals leave out the long waits in which the patient chose to wait longer (NBHW, personal communication, e-mail of 5 November 2026), so the share of a region also depends on how it registers such waits, which the sensitivity analysis PC adds back. The design is descriptive and supports no causal reading of the regional differences.

## Conclusions

Published waiting-time statistics hold more than the regional averages by which they are usually read. In Swedish specialised care the inequality in long waits between the strata of region, sex and age lay mainly between regions, the region modified the sex-age differences more in treatment than in first visits, and a strategy directed at the high-risk strata would leave part of the long waits out. S-MAIHDA, as set out in its preprint and in its application to the European Social Survey, could be applied in full to the tables that the NBHW already publishes. The format of those tables, with masking of small cells and crossing of region, sex and age only, sets what the analysis can show.

Whether socioeconomic position also structures the waits remains unknown for these data. The results can be given to decision makers in a standard form, a report sheet that answers the same questions in plain words. In this form the epidemiological analysis can support decisions and action, since the heterogeneity around the regional averages is usually not shown to decision makers and is therefore hard to act on. A finding that sex and age change the shares little is also informative, since it shows, rather than assumes, that the regional share summarises those dimensions. The AI-assisted workflow of the analysis hub delivered the analysis from a locked specification with every number read from a locked results file, the main analysis agreed with a validation in Stata outside the workflow, and the hub is openly available and developed further.

## Data Availability

The data analysed are openly available from the statistical database on waiting times in specialised care of the National Board of Health and Welfare (Socialstyrelsen). The extract, the locked specification, the stratum tables, the locked results file, the reports, the analysis log and the Stata validation kit are deposited in the study repository vt-specialised-smaihda v1.0.0 (https://doi.org/10.5281/zenodo.25060891). The analysis can be run again from the specification with smaihda-hub v1.6.0 (https://doi.org/10.5281/zenodo.25057073).

https://doi.org/10.5281/zenodo.25057073

https://sdb.socialstyrelsen.se/vantetider-specialiserad-vard

## List of abbreviations

A-SD: Area-sociodemographic.
AI: Artificial intelligence.
AIHDA: Analysis of individual heterogeneity and discriminatory accuracy.
ARD: Absolute risk difference.
CCI: Contextual clustering of inequalities.
CI: Confidence interval.
CMI: Contextual modification of inequalities.
coAUC: Contextual area under the receiver operating characteristic curve, with the strata at their observed sizes.
coAUC*: coAUC with every context given the same size.
coAUC*EAR: coAUC* with the regions ranked by their EAR.
DA: Discriminatory accuracy.
EAR: Equivalent Average Rate. ESS: European Social Survey.
G: Additive shared gradient.
GCE: General contextual effects.
H1 to H6: Handlings of the masked cells.
MAIHDA: Multilevel analysis of individual heterogeneity and discriminatory accuracy.
NBHW: National Board of Health and Welfare Sweden.
OECD: Organisation for Economic Co-operation and Development.
p*: Plain mean of the stratum proportions.
PC: Sensitivity analysis with the patient-chosen long waits added. Region
ARD*: Region EAR minus p*.
ROC: Receiver operating characteristic.
S-MAIHDA: Simple-Means MAIHDA.
SALAR: Swedish Association of Local Authorities and Regions.
SCE: Specific contextual effects.
VPC: Variance partition coefficient.
VPC*: VPC on the probability scale with every stratum given the same size and corrected for binomial noise.
Δ: Stratum ARD.
δ: Shared stratum ARD component.
γ: Stratum ARD modification component.

## Declarations

### Ethics approval and consent to participate

The study used only aggregated statistics that the NBHW publishes openly. Before publication the agency applies disclosure control, which masks small cells and the cells from which they could be derived, to prevent the identification of individuals. The study did not process sensitive personal data or personal data on criminal offences, involved no physical intervention or biological material, and no individuals were contacted. Under sections 3 and 4 of the Swedish Act on Ethical Review of Research Involving Humans (2003:460), ethical review and consent to participate were therefore not required.

### Consent for publication

Not applicable.

### Availability of data and materials

The data analysed are openly available from the statistical database on waiting times in specialised care of the NBHW (9). The extract, the locked specification, the stratum tables, the locked results file, the reports, the analysis log and the Stata validation kit are deposited in the study repository vt-specialised-smaihda v1.0.0 (42) (https://doi.org/10.5281/zenodo.25060891). The analysis can be run again from the specification with smaihda-hub v1.6.0 (25) (https://doi.org/10.5281/zenodo.25057073).

Project name: smaihda-hub. Project home page: https://github.com/Lund-University-Social-Epidemiology/smaihda-hub. Archived version: v1.6.0, https://doi.org/10.5281/zenodo.25057073. Operating system: Tested on Linux (Ubuntu 24.04). Programming languages: Python and R. Other requirements: Python 3.13 with the packages pinned in the release, R 4.3 with lme4. Licence: MIT for the code, CC BY 4.0 for the documentation. Restrictions to use by non-academics: None.

### Authors’ contributions

JÖ is the guarantor of the study and accepts full responsibility for the integrity of the work. The study forms part of JÖ’s doctoral thesis under the supervision of JM. JÖ conceived the study, acquired the data, specified the study design and took the analytical decisions. Using the AI-assisted workflow described in Methods, JÖ performed the analyses and drafted the manuscript, and reviewed every output of the workflow. JM developed S-MAIHDA and the smaihda software applied in the study, and led the European Social Survey application whose programs the analysis adapts. JM supervised the work as principal investigator and contributed methodological expertise to the study design and the interpretation of findings. RPV critically reviewed the statistical analysis and the handling of the raw data, rebuilt the stratum tables from the published extract, and validated the main analysis in Stata outside the AI-assisted workflow. PM contributed to the interpretation of the findings and critically reviewed the drafts of the manuscript. All authors contributed to the writing, critically revised the manuscript for important intellectual content, and approved the final version.

## Acknowledgements

We thank the NBHW for answering our questions on the waiting-time statistics and for collecting and providing the data. We appreciate the support received from Region Skåne Council for the project “Healthcare quality with focus on equity”.

## Additional files

**Additional file 1** (.pdf). Data, masking and composition of the regions. The construction of the stratum tables, the masked and non-reported cells, the flags of the data report and the sex and age composition of the regions.

**Additional file 2** (.pdf). Analytical measures and the decomposition of every stratum. The measures of S-MAIHDA as applied here, the crude share, EAR and region ARD* of every region, and the stratum ARD, shared stratum ARD component and stratum ARD modification component of every stratum, with the count of modification components beyond 1.96 standard errors, for both phases.

**Additional file 3** (.pdf). Sensitivity analyses. The patient-chosen long waits added to the case and the denominator (PC), the handlings H2 to H6 of the masked treatment cells, and the intervals of the summary measures, with the cluster bootstrap over regions for comparison.

**Additional file 4** (.pdf). Comparison with random-effects MAIHDA. Binomial random-intercept models for the A-SD strata and for the regions, with the stratum shares, the VPC on the probability scale and the classification.

**Additional file 5** (.pdf). Report sheet. The report sheet for decision makers, answering Q1 to Q6 for first visit and treatment: The coAUC* and the coAUC of the A-SD strata on the categorisation bands, the shares by region and A-SD stratum, and the answer to each question in plain words with the measure behind it. Every value is written by a program from the locked results file. Point estimates, with the intervals in Table 3.

## References

1. Siciliani L, Borowitz M, Moran V, editors. Waiting Time Policies in the Health Sector: What Works? Paris: OECD Publishing; 2013. doi: 10.1787/9789264179080-en

2. OECD. Waiting Times for Health Services: Next in Line. Paris: OECD Publishing; 2020. doi: 10.1787/242e3c8c-en

3. Casales Morici B, Augustsson H, Hasson H, Ebbevi D. Information and support to patients when the waiting time guarantee cannot be fulfilled: a qualitative study. International Journal for Equity in Health. 2023;22:130. doi: 10.1186/s12939-023-01935-1

4. Regeringens proposition 2009/10:67. Stärkt ställning för patienten – vårdgaranti, fast vårdkontakt och förnyad medicinsk bedömning. Stockholm: Socialdepartementet; 2009.

5. Hälso- och sjukvårdslag (2017:30). Stockholm: Svensk författningssamling; 2017.

6. Hälso- och sjukvårdsförordning (2017:80). Stockholm: Svensk författningssamling; 2017.

7. Makenzius M, Skoog-Garås E, Lindqvist N, Forslund M, Tegnell A. Health disparities based on neighbourhood and social conditions: Open Comparisons - an indicator-based comparative study in Sweden. Public Health. 2019;174:97–101. doi: 10.1016/j.puhe.2019.06.003

8. Öberg J, Khalaf K, Perez-Vicente R, Johnell K, Fastbom J, Merlo J. Geographic and socioeconomic differences in potentially inappropriate medication among older adults - applying a simplified analysis of individual heterogeneity and discriminatory accuracy (AIHDA) for basic comparisons of healthcare quality. BMC Health Services Research. 2025;25(1):1144. doi: 10.1186/s12913-025-13335-y

9. Socialstyrelsen. Statistikdatabas för väntetider till specialiserad vård: genomförda första besök och behandlingar [Internet]. Stockholm: Socialstyrelsen (National Board of Health and Welfare); 2026 [cited 2026 Sep 17]. Available from: https://sdb.socialstyrelsen.se/vantetider-specialiserad-vard/

10. Myndigheten för vårdanalys. Varierande väntan på vård: analys och uppföljning av den nationella vårdgarantin. Myndigheten för vårdanalys; 2015. Report No.: Rapport 2015:5.

11. Siciliani L, Verzulli R. Waiting times and socioeconomic status among elderly Europeans: evidence from SHARE. Health Economics. 2009;18(11):1295–306. doi: 10.1002/hec.1429

12. Siciliani L. Inequalities in waiting times by socioeconomic status – a possible causal mechanism. Israel Journal of Health Policy Research. 2014;3:38. doi: 10.1186/2045-4015-3-38

13. García-Corchero JD, Jiménez-Rubio D. Waiting times in healthcare: equal treatment for equal need? International Journal for Equity in Health. 2022;21:184. doi: 10.1186/s12939-022-01799-x

14. Pepe MS, Janes H, Longton G, Leisenring W, Newcomb P. Limitations of the odds ratio in gauging the performance of a diagnostic, prognostic, or screening marker. American Journal of Epidemiology. 2004;159(9):882–90. doi: 10.1093/aje/kwh101

15. Merlo J, Mulinari S, Wemrell M, Subramanian SV, Hedblad B. The tyranny of the averages and the indiscriminate use of risk factors in public health: The case of coronary heart disease. SSM - Population Health. 2017;3:684–98. doi: 10.1016/j.ssmph.2017.08.005

16. Merlo J. Invited commentary: multilevel analysis of individual heterogeneity - a fundamental critique of the current probabilistic risk factor epidemiology. American Journal of Epidemiology. 2014;180(2):208–12. doi: 10.1093/aje/kwu108

17. Merlo J. Multilevel analysis of individual heterogeneity and discriminatory accuracy (MAIHDA) within an intersectional framework. Social Science & Medicine. 2018;203:74–80. doi: 10.1016/j.socscimed.2017.12.026

18. Evans CR, Williams DR, Onnela J-P, Subramanian SV. A multilevel approach to modeling health inequalities at the intersection of multiple social identities. Social Science & Medicine. 2018;203:64–73. doi: 10.1016/j.socscimed.2017.11.011

19. Khalaf K, Axelsson Fisk S, Ekberg-Jansson A, Leckie G, Perez-Vicente R, Merlo J. Geographical and sociodemographic differences in discontinuation of medication for Chronic Obstructive Pulmonary Disease - A Cross-Classified Multilevel Analysis of Individual Heterogeneity and Discriminatory Accuracy (MAIHDA). Clinical Epidemiology. 2020;12:783–96. doi: 10.2147/CLEP.S247368

20. Rodriguez-Lopez M, Merlo J, Perez-Vicente R, Austin P, Leckie G. Cross-classified Multilevel Analysis of Individual Heterogeneity and Discriminatory Accuracy (MAIHDA) to evaluate hospital performance: the case of hospital differences in patient survival after acute myocardial infarction. BMJ Open. 2020;10(10):e036130. doi: 10.1136/bmjopen-2019-036130

21. Merlo J, Öberg J, Khalaf K, Perez-Vicente R, Leckie G. Geographical and sociodemographic differences in statin dispensation after acute myocardial infarction in Sweden: a register-based prospective cohort study applying analysis of individual heterogeneity and discriminatory accuracy (AIHDA) for basic comparisons of healthcare quality. BMJ Open. 2023;13(9):e063117. doi: 10.1136/bmjopen-2022-063117

22. Merlo J, Bashir NZ, Rodriguez-Lopez M, Khalaf K, Öberg J, Perez-Vicente R. Describing health inequalities without distortion: Simple-Means MAIHDA vs Random-Effects MAIHDA. medRxiv. 2026. doi: 10.64898/2026.08.17.26360592

23. Merlo J, Öberg J, Rodriguez-Lopez M, Perez-Vicente R. Inequalities in self-rated health across European Union countries: a Simple-Means MAIHDA demonstration using the European Social Survey. medRxiv. 2026. doi: 10.64898/2026.10.20.26366006

24. Öberg J, Perez-Vicente R, Lindström M, Midlöv P, Merlo J. Evaluating healthcare quality and inequities using generative AI: a simulation study of potentially inappropriate medication among older adults analyzed via the framework analysis of individual heterogeneity and discriminatory accuracy (AIHDA). Discover Artificial Intelligence. 2025;5(1):175. doi: 10.1007/s44163-025-00444-0

25. Öberg J, Merlo J. smaihda-hub: an analysis hub for Simple-Means MAIHDA, version 1.6.0 [Internet]. Zenodo; 2026 [cited 2026 Dec 10]. Available from: 10.5281/zenodo.25057073

26. Socialstyrelsen. Historik om Väntetidsdatabasen [Internet]. Stockholm: Socialstyrelsen; 2026 [updated 2026 May 18; cited 2026 Dec 10]. Available from: https://socialstyrelsen.se/statistik-och-data/register/vantetidsdatabasen/historik-om-vantetidsdatabasen/

27. Socialstyrelsen. Framställning och kvalitet – Väntetidsdatabasen [Internet]. Stockholm: Socialstyrelsen; 2026 [updated 2026 May 18; cited 2026 Dec 10]. Available from: https://socialstyrelsen.se/statistik-och-data/register/vantetidsdatabasen/framstallning-och-kvalitet-vantetidsdatabasen/

28. Socialstyrelsen. Metadatafil med Väntetidsdatabasens variabler och datamängder [Internet]. Version 1.0.0. Stockholm: Socialstyrelsen; 2026 [updated 2026 May 18; cited 2026 Dec 10]. Available from: https://www.socialstyrelsen.se/siteassets/sharepoint-dokument/dokument-webb/statistik/statistik-register-vantetidsdatabasen-metadata.xlsx

29. Merlo J, Ranstam J, Råstam L, Wessling A, Melander A. Age standardisation of drug utilisation: comparisons of different methods using cardiovascular drug data from Sweden and Spain. European Journal of Clinical Pharmacology. 1994;46(5):393–8. doi: 10.1007/BF00191899

30. Rose G. Sick individuals and sick populations. International Journal of Epidemiology. 1985;14(1):32–8.

31. Merlo J, Wagner P, Leckie G. A simple multilevel approach for analysing geographical inequalities in public health reports: The case of municipality differences in obesity. Health & Place. 2019;58:102145. doi: 10.1016/j.healthplace.2019.102145

32. Merlo J, Bashir NZ, Rodriguez-Lopez M, Khalaf K, Öberg J, Perez-Vicente R. smaihda: Simple-Means MAIHDA for binary outcomes in Stata, Python and R, version 1.10.0 [Internet]. Zenodo; 2026 [cited 2026 Dec 10]. Available from: 10.5281/zenodo.24404839

33. Bates D, Mächler M, Bolker B, Walker S. Fitting Linear Mixed-Effects Models Using lme4. Journal of Statistical Software. 2015;67(1):1–48. doi: 10.18637/jss.v067.i01

34. Merlo J, Bashir NZ, Rodriguez-Lopez M, Khalaf K, Öberg J, Perez-Vicente R. smaihda: Simple-Means MAIHDA for binary outcomes in Stata, Python and R, version 1.9.0 [Internet]. Zenodo; 2026 [cited 2026 Dec 10]. Available from: 10.5281/zenodo.24404838

35. Janlöv N, Blume S, Glenngård AH, Hanspers K, Anell A, Merkur S. Sweden: health system review. Health Systems in Transition. 2023;25(4):i-198.

36. Johar M, Jones G, Keane M, Savage E, Stavrunova O. Geographic differences in hospital waiting times. Economic Record. 2012;88(281):165–81. doi: 10.1111/j.1475-4932.2011.00785.x

37. Riganti A, Siciliani L, Fiorio CV. The effect of waiting times on demand and supply for elective surgery: evidence from Italy. Health Economics. 2017;26(S2):92–105. doi: 10.1002/hec.3545

38. Simonsen NF, Oxholm AS, Kristensen SR, Siciliani L. What explains differences in waiting times for health care across socioeconomic status? Health Economics. 2020;29(12):1764–85. doi: 10.1002/hec.4163

39. Merlo J. Epidemiology beyond averages: Reflections on civic responsibility and contextually structured individual heterogeneity. Annals of Epidemiology. 2026;115:78–84. doi: 10.1016/j.annepidem.2026.01.010

40. SOU 2026:38. Behovsstyrd vård. Stockholm: Socialdepartementet; 2026.

41. Ihre Lundgren C, Castor A, Ekerstad N. Svenska Läkaresällskapet: Därför säger vi nej till skärpt vårdgaranti. Altinget [Internet]. 2026 Nov 19 [cited 2026 Dec 10]. Available from: https://www.altinget.se/artikel/svenska-lakaresallskapet-darfor-sager-vi-nej-till-skarpt-vaardgaranti

42. Öberg J, Perez Vicente R, Midlöv P, Merlo J. Waiting times for specialised care in Sweden: data, locked results and reports of a Simple-Means MAIHDA of published statistics (SDB-20261208-vt-specialised), version 1.0.0 [Internet]. Zenodo; 2026 [cited 2026 Dec 10]. Available from: 10.5281/zenodo.25060891

