## Additional files 1 to 5 for "Beyond the regional average: Waiting times for specialised care in Sweden analysed with Simple-Means MAIHDA of published statistics, a nationwide cross-sectional study"

### Additional file 1. Data, masking and composition of the regions

This file describes the construction of the stratum tables, the masked and non-reported cells, the flags of the data report and the sex and age composition of the regions. Every number comes from the locked results file of the analysis.

#### Construction of the stratum tables

The strata are the combinations of region, sex and age. The months are pooled, so that each stratum combines the contacts of all months of the analysis. Table S1.1 describes the analytical sample and Figure 1 of the main text the flow into it. The full report of the analysis gives the contacts and the share of long waits by region and month and the national series by month, and the data report gives every check of the build. Both are deposited in the study repository (https://doi.org/10.5281/zenodo.25060891).

Known breaks in the reporting of the source, from the specification. From September 2025, in Södermanland: New record system. Source: Socialstyrelsen e-mail of 5 November 2026. From October 2025, in Dalarna: New record system. Source: Socialstyrelsen e-mail of 5 November 2026. From November 2025, in Blekinge: New record system. Source: Socialstyrelsen e-mail of 5 November 2026. The breaks are reported, not acted on.

**First visit.** The analytical sample holds 2,665,119 contacts and counts 439,191 long waits (16.5%) in 252 occupied strata of the 252 cells of the region by stratum grid (21 regions by 12 sociodemographic strata), 13 months pooled. The checksums of the specification hold. Of the 273 region-months, 3 were not reported by the region (Blekinge November 2025, Blekinge December 2025 and Västerbotten July 2026). No cell was masked. The strata added up to the published margin in 270 of the 270 region-months where every cell was visible. No stratum is below the minimum size of the engine, minn = 10. No stratum holds fewer than 30 contacts. The smallest stratum, men aged 18–34 in Gotland, held 1,309 contacts.

The anomaly rule of the data report compares the share of each region-month in the national total of the month with the median share of the region. It flags 1 region-month: Södermanland September 2025 (low, 0.31 times the median share). The flags are reported, not acted on. The rule on the share of cases flags 24 region-months whose share of long waits, compared with the national share of the same month, departs from the median of that comparison for the region by more than 3 standard errors and 5 percentage points, so that a change common to all regions is not flagged, and 2 of the 3 level shifts of that comparison at the known breaks by the same limits. These flags are reported in the data report, not acted on.

**Treatment.** The analytical sample holds 924,126 contacts and counts 127,091 long waits (13.8%) in 250 occupied strata of the 252 cells of the region by stratum grid (21 regions by 12 sociodemographic strata), 13 months pooled. The checksums of the specification hold. Of the 273 region-months, 2 were not reported by the region (Blekinge November 2025 and Västerbotten July 2026). The publisher masked 229 stratum-months in 49 region-months, 3,059 contacts (0.33% of the published total of 927,185), derived from the published margins of the region. They are left out of the main analysis (complete case) and allocated or dropped in the sensitivity analyses. The strata added up to the published margin in 222 of the 222 region-months where every cell was visible. 2 strata hold no contacts once the masked cells are left out. No stratum is below the minimum size of the engine, minn = 10. 3 of the 250 strata hold fewer than 30 contacts. They are not drawn in Figure 2 of the main text or in the strip plots of the report sheet, and they are left out of the range of stratum shares of Question 1 and of the most evident modification components of Question 2. The smallest stratum, women aged 0–17 in Västerbotten, held 18 contacts.

The anomaly rule of the data report compares the share of each region-month in the national total of the month with the median share of the region. It flags 10 region-months: Södermanland September 2025 (low, 0.11 times the median share), Blekinge July 2025 (high, 2.47 times the median share), Blekinge August 2025 (high, 3.01 times the median share), Blekinge September 2025 (high, 2.97 times the median share), Blekinge October 2025 (high, 2.86 times the median share), Blekinge February 2026 (low, 0.03 times the median share), Blekinge March 2026 (low, 0.04 times the median share), Blekinge July 2026 (low, 0.21 times the median share), Västerbotten July 2025 (low, 0.47 times the median share) and Norrbotten July 2025 (low, 0.37 times the median share). The flags are reported, not acted on. The rule on the share of cases flags 60 region-months whose share of long waits, compared with the national share of the same month, departs from the median of that comparison for the region by more than 3 standard errors and 5 percentage points, so that a change common to all regions is not flagged, and 1 of the 3 level shifts of that comparison at the known breaks by the same limits. These flags are reported in the data report, not acted on.

#### Composition of the regions

**Table S1.1.** Distribution of the variables used in the 21 regions, July 2025 to July 2026. Analytical sample (First visit N = 2,665,119, Treatment N = 924,126).

| Region | N | Women | 0–17 | 18–34 | 35–49 | 50–64 | 65–79 | 80+ | Long waits |
| --- | --- | --- | --- | --- | --- | --- | --- | --- | --- |
| *A. First visit* | | | | | | | | | |
| Stockholm (AB) | 903,613 | 60.5 | 20.3 | 17.8 | 18.9 | 18.2 | 16.6 | 8.1 | 5.3 |
| Uppsala (C) | 126,205 | 62.7 | 11.7 | 19.7 | 16.5 | 18.6 | 22.4 | 11.1 | 16.5 |
| Södermanland (D) | 60,086 | 54.0 | 15.3 | 11.7 | 12.9 | 18.6 | 26.7 | 14.8 | 24.1 |
| Östergötland (E) | 96,738 | 57.2 | 14.0 | 13.1 | 13.6 | 19.0 | 26.5 | 13.7 | 23.0 |
| Jönköping (F) | 69,791 | 53.1 | 16.3 | 10.7 | 11.9 | 18.6 | 27.2 | 15.3 | 11.7 |
| Kronoberg (G) | 31,853 | 54.7 | 15.2 | 14.4 | 14.9 | 18.5 | 23.6 | 13.4 | 13.0 |
| Kalmar (H) | 51,642 | 53.4 | 13.5 | 10.8 | 12.5 | 19.0 | 28.4 | 15.7 | 16.4 |
| Gotland (I) | 27,229 | 60.9 | 11.1 | 17.1 | 16.6 | 18.1 | 24.1 | 13.1 | 12.6 |
| Blekinge (K) | 36,577 | 52.6 | 11.7 | 11.3 | 12.0 | 20.2 | 29.0 | 15.8 | 25.7 |
| Skåne (M) | 280,854 | 55.0 | 17.1 | 13.6 | 14.3 | 18.5 | 23.2 | 13.2 | 20.9 |
| Halland (N) | 71,663 | 54.9 | 14.4 | 12.6 | 13.5 | 19.4 | 25.9 | 14.1 | 14.3 |
| Västra Götaland (O) | 385,079 | 55.8 | 17.1 | 15.4 | 15.1 | 17.8 | 22.5 | 12.0 | 17.9 |
| Värmland (S) | 49,243 | 54.5 | 12.2 | 12.4 | 12.9 | 19.2 | 28.8 | 14.6 | 31.7 |
| Örebro (T) | 72,001 | 57.4 | 14.8 | 16.6 | 13.9 | 18.4 | 24.0 | 12.3 | 34.5 |
| Västmanland (U) | 74,127 | 59.3 | 12.9 | 15.9 | 16.2 | 19.2 | 23.5 | 12.4 | 17.1 |
| Dalarna (W) | 61,354 | 54.7 | 11.6 | 12.8 | 12.7 | 18.2 | 29.8 | 14.9 | 28.4 |
| Gävleborg (X) | 63,122 | 54.3 | 12.8 | 12.1 | 13.1 | 20.0 | 28.5 | 13.5 | 32.4 |

| **Region** | **N** | **Women** | **0–17** | **18–34** | **35–49** | **50–64** | **65–79** | **80+** | **Long waits** |
|---|---|---|---|---|---|---|---|---|---|
| Västernorrland (Y)[a] | 58,973 | 54.5 | 14.6 | 11.2 | 11.9 | 19.4 | 28.0 | 15.0 | 31.6 |
| Jämtland Härjedalen (Z)[a] | 34,856 | 59.0 | 14.3 | 16.7 | 16.5 | 18.1 | 23.2 | 11.1 | 28.6 |
| Västerbotten (AC)[a] | 64,871 | 54.2 | 14.0 | 13.9 | 12.9 | 18.2 | 27.8 | 13.2 | 41.9 |
| Norrbotten (BD)[a] | 45,242 | 54.1 | 13.8 | 12.2 | 12.1 | 19.1 | 28.1 | 14.7 | 35.3 |
| All regions | 2,665,119 | 57.5 | 16.7 | 15.4 | 15.8 | 18.5 | 22.1 | 11.5 | 16.5 |
| *B. Treatment* | | | | | | | | | |
| Stockholm (AB) | 421,682 | 53.7 | 5.9 | 11.0 | 14.7 | 21.3 | 28.6 | 18.5 | 2.1 |
| Uppsala (C) | 19,908 | 52.9 | 4.1 | 12.4 | 14.6 | 21.6 | 32.9 | 14.4 | 19.5 |
| Södermanland (D) | 11,696 | 54.2 | 3.6 | 5.7 | 11.1 | 20.0 | 35.9 | 23.7 | 31.0 |
| Östergötland (E) | 35,649 | 53.7 | 4.8 | 11.2 | 11.8 | 17.9 | 34.3 | 19.9 | 27.8 |
| Jönköping (F) | 26,011 | 53.4 | 4.4 | 6.2 | 8.6 | 16.8 | 40.2 | 23.9 | 9.3 |
| Kronoberg (G) | 13,428 | 50.2 | 4.2 | 5.4 | 8.3 | 16.1 | 34.2 | 31.8 | 12.6 |
| Kalmar (H) | 19,347 | 53.6 | 4.5 | 7.3 | 9.3 | 17.5 | 36.4 | 25.0 | 19.1 |
| Gotland (I) | 3,691 | 57.3 | 2.0 | 6.0 | 13.0 | 20.0 | 33.3 | 25.7 | 20.0 |
| Blekinge (K) | 12,362 | 49.4 | 5.5 | 7.8 | 9.4 | 19.4 | 35.6 | 22.4 | 27.8 |
| Skåne (M) | 83,538 | 56.2 | 9.2 | 17.2 | 17.6 | 20.2 | 24.1 | 11.7 | 23.5 |
| Halland (N) | 11,441 | 51.6 | 6.4 | 8.3 | 12.6 | 19.6 | 30.3 | 22.8 | 27.6 |
| Västra Götaland (O) | 134,664 | 53.4 | 6.7 | 11.4 | 12.8 | 18.6 | 31.2 | 19.3 | 22.3 |
| Värmland (S) | 20,677 | 53.4 | 5.8 | 7.5 | 10.4 | 17.9 | 35.8 | 22.6 | 38.7 |
| Örebro (T) | 10,729 | 50.9 | 3.7 | 9.4 | 12.5 | 22.4 | 34.2 | 17.9 | 42.4 |
| Västmanland (U) | 39,395 | 54.3 | 3.1 | 6.3 | 7.9 | 13.6 | 34.8 | 34.3 | 10.0 |
| Dalarna (W) | 18,304 | 53.8 | 6.2 | 8.5 | 10.9 | 18.4 | 35.8 | 20.2 | 24.9 |
| Gävleborg (X) | 3,370 | 54.9 | 0.0 | 1.8 | 8.1 | 20.9 | 44.3 | 24.9 | 30.7 |
| Västernorrland (Y)[a] | 12,576 | 52.9 | 5.8 | 6.6 | 10.2 | 20.8 | 37.0 | 19.5 | 20.8 |
| Jämtland Härjedalen (Z)[a] | 9,760 | 53.9 | 4.6 | 8.2 | 11.2 | 18.4 | 35.6 | 21.9 | 38.5 |

| Region | N | Women | 0–17 | 18–34 | 35–49 | 50–64 | 65–79 | 80+ | Long waits |
|---|---|---|---|---|---|---|---|---|---|
| Västerbotten (AC)[a] | 7,949 | 52.0 | 0.5 | 2.9 | 7.7 | 18.1 | 46.2 | 24.6 | 50.7 |
| Norrbotten (BD)[a] | 7,949 | 51.7 | 6.4 | 7.3 | 8.2 | 19.6 | 38.3 | 20.2 | 42.7 |
| All regions | 924,126 | 53.7 | 5.9 | 10.6 | 13.3 | 19.8 | 30.8 | 19.6 | 13.8 |

N is the number of contacts. The other columns are percentages of the contacts of the region, by sex and age, and the share of cases, the outcome of the panel. A long wait is a contact completed after more than 90 days, the limit of the care guarantee. [a] Northern healthcare region, the group of regions marked in the figures. Source: Väntetider till specialiserad vård, Status: Genomförd, extracted 17 September 2026, licence CC0 1.0.

### Additional file 2. Analytical measures and the decomposition of every stratum

This file gives the measures of S-MAIHDA as applied in the analysis, the crude share, EAR and region ARD* of every region and the decomposition of every A-SD stratum, for both phases. Every number comes from the locked results file of the analysis. SD stratum: A combination of sex and age. A-SD stratum: A combination of region, sex and age. The ESS preprint is the S-MAIHDA application to the European Social Survey, and S2 Text its supplement with the formulas.

#### Measures

The analysis applies Simple-Means MAIHDA (S-MAIHDA) as the S-MAIHDA preprint defines it, version 2, and reads the measures by the questions of the ESS preprint, version 2, Sections 2.3.1 and 2.3.2, with their formulas in S2 Text of the ESS preprint. The region is the context, and the strata are the combinations of region, sex and age, kept intact. Every measure is computed from the observed shares of the area-sociodemographic (A-SD) strata, and no model is fitted for the main results. The engine is smaihda 1.10.0 in Python. Its R version recomputes every point estimate as a check. The counts are of contacts, not of persons: A person can be counted more than once, so that the measures describe contacts.

**Specific contextual effects (Table S2.1).** The reference, $p^*$, is the plain mean of the stratum shares. The region EAR, $p^*\_region$, is the share of the region standardised for composition, the plain mean of its stratum shares, and the region ARD* is its difference from $p^*$. The stratum ARD, $\Delta\_stratum$, is the difference of a stratum from the EAR of its region. Its mean over the regions is the shared stratum ARD component, $\delta\_SD$, and the rest is the stratum ARD modification component, $\gamma\_stratum$. Each observed share is the exact sum $p\_stratum = p^* + \text{region ARD}^* + \delta\_SD + \gamma\_stratum$. A modification component beyond 1.96 standard errors, computed with $(\text{cases} + 1)/(n + 2)$, is counted against the count expected by chance, 5% of the strata.

**General contextual effect (Table S2.2).** The standardised variance partition coefficients, VPC*, of the region and of the A-SD strata are computed as if all strata had the same size and corrected for binomial noise. The inequality between the strata splits into the CCI, the part between regions, G, the additive shared gradient, and the CMI, the part carried by the stratum ARD modification components. The coAUC* is the contextual area under the ROC curve with every context of the same size, for the A-SD strata and for the region, and the coAUC*EAR represents each region by its EAR, so that it is standardised for size and composition.

**Discriminatory accuracy.** The coAUC counts every contact once, with the strata at their observed sizes. At the threshold of the crude overall share, the strata at or above it are classified as high risk, and the sensitivity, specificity, positive predictive value, false negatives and false positives follow.

The coAUC* and the coAUC are rated with the bands of Table 1 of the main text, an approximate guide.

**Uncertainty (ESS preprint, Section 2.4, and S2 Text, B.6).** The regions and the strata are the observed set, not a sample of exchangeable contexts. The 95% confidence intervals come from the within-context bootstrap: The regions and the strata are held fixed and the contacts are resampled within each cell, B = 2,000 replicates with seed 2026, and the percentile intervals are recentred on the estimate and truncated. The minimum stratum size of the engine is minn = 10: A measure that gives every stratum the same weight uses the strata with at least minn contacts, and a measure that counts contacts uses every stratum (smaihda, note of version 1.6.2). Strata with fewer than 30 contacts are left out of Figure 2 of the main text, outlined with a dotted line in Figures S2.1 and S2.2 and drawn hollow in Figure S4.1 of Additional file 4. They are also left out of the selection of the most evident modification components of Question 2 (Q2).

**Table S2.1.** Specific contextual effects (SCE): Crude and standardised shares (p) and absolute risk differences (ARD, here differences of shares), with the formula and the number of values (N) of each term.

| SCE term (ARD, probability scale) | Formula | N |
|---|---|---|
| Overall share | p = cases / n | 1 |
| Overall standardised share (EAR), the reference | p* = (1/K) Σ p_stratum | 1 |
| Region share | p_region = cases / n | 21 |
| Region standardised share (EAR) | p*_region = (1/S) Σ_SD p_stratum | 21 |
| Region standardised ARD | region ARD* = p*_region − p* | 21 |
| Stratum ARD | Δ_stratum = p_stratum − p*_region | 252 and 250 |
| Shared stratum ARD component | δ_SD = mean of Δ_stratum over the regions | 12 |
| Stratum ARD modification component | γ_stratum = Δ_stratum − δ_SD = O − E | 252 and 250 |
| Expected stratum share (E) | E = p*_region + δ_SD = p* + region ARD* + δ_SD | 252 and 250 |
| Observed stratum share (O) | p_stratum = cases / n = p* + region ARD* + δ_SD + γ_stratum | 252 and 250 |

K is the number of occupied area-sociodemographic (A-SD) strata and S the number of sociodemographic (SD) strata of the region. An asterisk (*) marks a standardised quantity, computed as if all strata had the same size. For a share this is the equivalent average rate (EAR): Applied to the strata of the region, it gives the region EAR, p*_region, the share standardised for composition. The crude share of the region keeps its strata at their observed sizes. p_stratum is observed and carries no asterisk. Δ_stratum, δ_SD and γ_stratum are measured from references with an asterisk. Where a cell of N holds a value for each outcome, the values follow the order of the outcomes: First visit and Treatment.

**Table S2.2.** General contextual effect (GCE): Standardised variance partition coefficients (VPC*), shares of the inequality between strata (CCI, G and CMI) and the coAUC*, with the formula of each measure.

| **GCE measure** | **Formula** |
| --- | --- |
| *Probability scale* | |
| VPC* of the region, VPC*_region | VPC*_region = V*_A / V* |
| VPC* of the A-SD strata, VPC*_{A-SD} | VPC*_{A-SD} = (V*_A + V*_SD) / V* |
| Contextual clustering of inequalities, CCI | CCI = V*_A / (V*_A + V*_SD) |
| Additive shared gradient, G | G = V*_G / (V*_A + V*_SD) |
| Contextual modification of inequalities, CMI | CMI = V*_CMI / (V*_A + V*_SD), with CCI + G + CMI = 100% |
| *Discrimination scale* | |
| coAUC* of the A-SD strata | coAUC* = Σ_k Σ_l p_k (1 − p_l) h_kl / [Σ_k p_k Σ_l (1 − p_l)], with p_k = p_stratum, k = 1, …, K |
| coAUC* of the region | The same with p_k = p_region, k = 1, …, number of regions |
| coAUC*EAR of the region | The same with p_k = p*_region (EAR), k = 1, …, number of regions |

V*, the total individual variance of the outcome, V* = p*(1 − p*). It splits into V*_A, the variance of the region ARD* values, between regions, V*_SD, that of the stratum ARDs, Δ_stratum, between strata within regions, and V*_I, the variance within strata. V*_SD splits in turn into V*_G, the variance of the shared stratum ARD components, δ_SD, and V*_CMI, that of the stratum ARD modification components, γ_stratum (Table S2.1). V*_A + V*_SD is the inequality between the strata. Each variance between contexts is corrected for its expected binomial noise, which is added to V*_I so that the total does not change (S2 Text, B.3). In the coAUC*, every context enters with the same size, a share p_k of its contacts with the outcome and the rest without it, and h_kl = 1 if p_k > p_l, ½ if they are equal, 0 otherwise. The asterisk marks a measure computed as if all contexts had the same size, and the subscript EAR that each region is represented by its equivalent average rate.

#### The decomposition of every region and stratum

**Table S2.3.** Crude share, EAR and region ARD* of each region, first visit and treatment

| Region | First visit, crude share (%) | First visit, EAR (%) | First visit, region ARD* (percentage points) | Treatment, crude share (%) | Treatment, EAR (%) | Treatment, region ARD* (percentage points) |
| --- | --- | --- | --- | --- | --- | --- |
| Stockholm | 5.28 | 5.42 | −17.75 | 2.13 | 2.05 | −23.75 |
| Uppsala | 16.49 | 18.42 | −4.75 | 19.47 | 21.66 | −4.14 |
| Södermanland | 24.07 | 24.33 | +1.16 | 30.97 | 29.28 | +3.48 |
| Östergötland | 23.03 | 23.36 | +0.20 | 27.84 | 30.20 | +4.40 |
| Jönköping | 11.67 | 11.87 | −11.29 | 9.29 | 11.66 | −14.14 |

| Region | First visit, crude share (%) | First visit, EAR (%) | First visit, region ARD* (percentage points) | Treatment, crude share (%) | Treatment, EAR (%) | Treatment, region ARD* (percentage points) |
| --- | --- | --- | --- | --- | --- | --- |
| Kronoberg | 12.95 | 12.99 | −10.17 | 12.65 | 14.17 | −11.63 |
| Kalmar | 16.40 | 16.00 | −7.16 | 19.12 | 21.01 | −4.79 |
| Gotland | 12.60 | 13.22 | −9.95 | 20.02 | 18.41 | −7.39 |
| Blekinge | 25.67 | 26.17 | +3.01 | 27.75 | 27.87 | +2.07 |
| Skåne | 20.87 | 20.95 | −2.21 | 23.53 | 25.20 | −0.60 |
| Halland | 14.26 | 14.38 | −8.78 | 27.62 | 25.30 | −0.50 |
| Västra Götaland | 17.87 | 17.78 | −5.38 | 22.29 | 22.89 | −2.91 |
| Värmland | 31.67 | 31.65 | +8.49 | 38.71 | 40.78 | +14.98 |
| Örebro | 34.48 | 34.70 | +11.54 | 42.35 | 42.65 | +16.85 |
| Västmanland | 17.12 | 17.07 | −6.09 | 10.01 | 15.61 | −10.20 |
| Dalarna | 28.39 | 28.32 | +5.16 | 24.88 | 24.61 | −1.19 |
| Gävleborg | 32.42 | 32.80 | +9.63 | 30.65 | 30.16 | +4.36 |
| Västernorrland | 31.64 | 31.13 | +7.97 | 20.79 | 22.79 | −3.01 |
| Jämtland Härjedalen | 28.59 | 28.80 | +5.64 | 38.51 | 32.42 | +6.62 |
| Västerbotten | 41.92 | 41.78 | +18.62 | 50.72 | 45.86 | +20.06 |
| Norrbotten | 35.27 | 35.29 | +12.13 | 42.75 | 37.96 | +12.16 |

Regions in the order of the published statistics. Crude share: The share of long waits among the contacts of the region. EAR: The equivalent average rate, the plain mean of the stratum shares of the region. Region ARD*: The region EAR minus the reference p*, which was 23.16% for first visits and 25.80% for treatments. Shares in %, differences in percentage points.

**Figure S2.1a.** First visit. Q2. The stratum ARD of each A-SD stratum, its deviation from the EAR of its region (in brackets), in percentage points. Rows: The regions, ordered by EAR. Bottom row: The shared stratum ARD component of each sociodemographic stratum, the mean of its column over the regions. Red, above the EAR of the region. Blue, below. Bold: The Wilson 95% confidence interval of the stratum, shifted by the EAR of its region, excludes zero (166 of 252). Dotted outline: Strata with fewer than 30 contacts. Source: Väntetider till specialiserad vård, Status: Genomförd, extracted 17 September 2026.

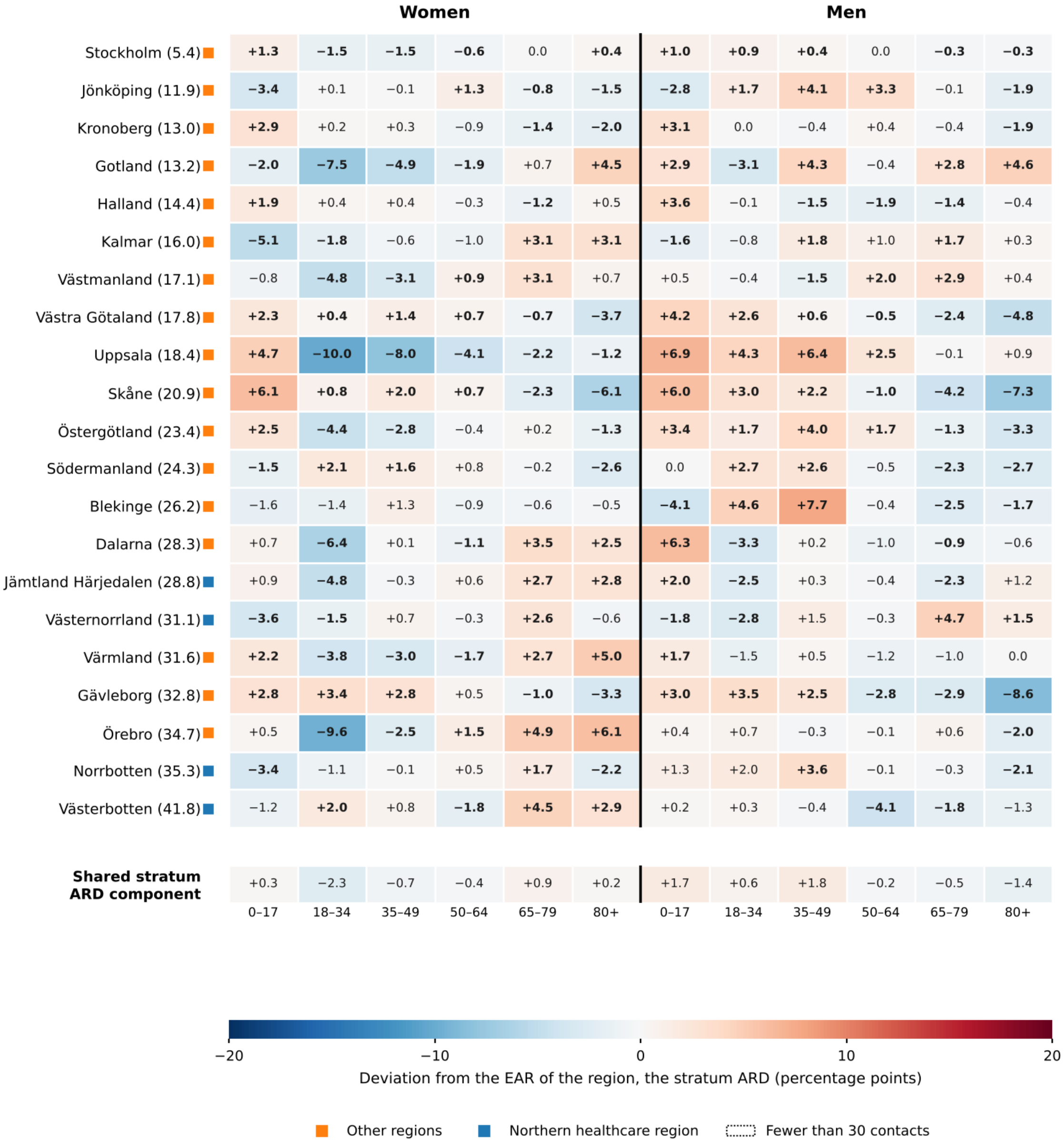


**Figure S2.1b.** Treatment. Q2. The stratum ARD of each A-SD stratum, its deviation from the EAR of its region (in brackets), in percentage points. Rows: The regions, ordered by EAR. Bottom row: The shared stratum ARD component of each sociodemographic stratum, the mean of its column over the regions. Red, above the EAR of the region. Blue, below. Bold: The Wilson 95% confidence interval of the stratum, shifted by the EAR of its region, excludes zero (160 of 250). Dotted outline: Strata with fewer than 30 contacts. Source: Väntetider till specialiserad vård, Status: Genomförd, extracted 17 September 2026.

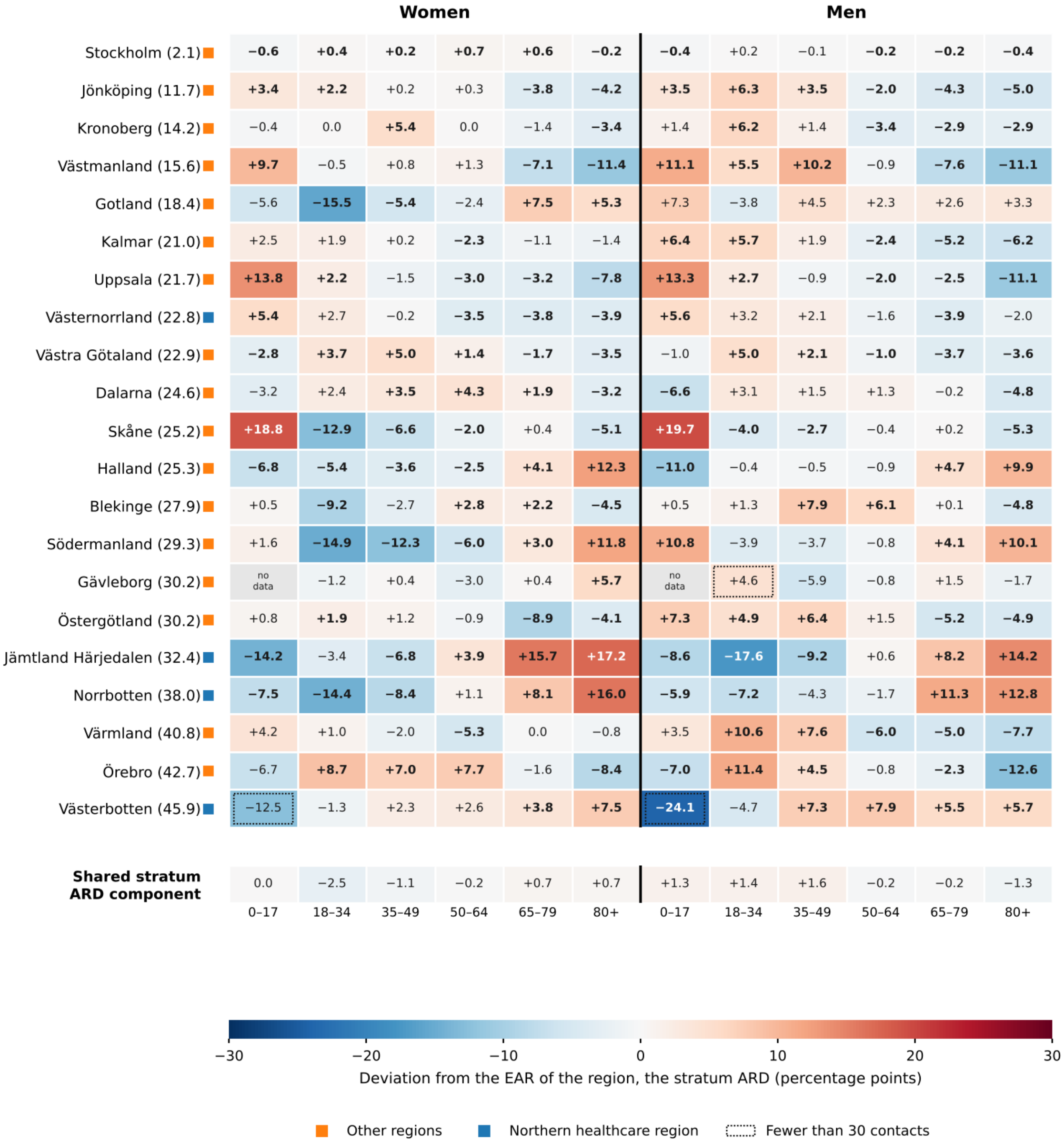

| | Women | | | | | | Men | | | | | |
|---|---|---|---|---|---|---|---|---|---|---|---|---|
| | 0–17 | 18–34 | 35–49 | 50–64 | 65–79 | 80+ | 0–17 | 18–34 | 35–49 | 50–64 | 65–79 | 80+ |
| Stockholm (2.1) | **−0.6** | **+0.4** | **+0.2** | **+0.7** | **+0.6** | **−0.2** | **−0.4** | +0.2 | −0.1 | **−0.2** | **−0.2** | **−0.4** |
| Jönköping (11.7) | **+3.4** | **+2.2** | +0.2 | +0.3 | **−3.8** | **−4.2** | **+3.5** | **+6.3** | **+3.5** | **−2.0** | **−4.3** | **−5.0** |
| Kronoberg (14.2) | −0.4 | 0.0 | **+5.4** | 0.0 | −1.4 | **−3.4** | +1.4 | **+6.2** | +1.4 | **−3.4** | **−2.9** | **−2.9** |
| Västmanland (15.6) | **+9.7** | −0.5 | +0.8 | +1.3 | **−7.1** | **−11.4** | **+11.1** | **+5.5** | **+10.2** | −0.9 | **−7.6** | **−11.1** |
| Gotland (18.4) | −5.6 | **−15.5** | **−5.4** | −2.4 | **+7.5** | **+5.3** | +7.3 | −3.8 | +4.5 | +2.3 | +2.6 | +3.3 |
| Kalmar (21.0) | +2.5 | +1.9 | +0.2 | **−2.3** | −1.1 | −1.4 | **+6.4** | **+5.7** | +1.9 | **−2.4** | **−5.2** | **−6.2** |
| Uppsala (21.7) | **+13.8** | **+2.2** | −1.5 | **−3.0** | **−3.2** | **−7.8** | **+13.3** | **+2.7** | −0.9 | **−2.0** | **−2.5** | **−11.1** |
| Västernorrland (22.8) | **+5.4** | +2.7 | −0.2 | **−3.5** | **−3.8** | **−3.9** | **+5.6** | +3.2 | +2.1 | −1.6 | **−3.9** | −2.0 |
| Västra Götaland (22.9) | **−2.8** | **+3.7** | **+5.0** | **+1.4** | **−1.7** | **−3.5** | −1.0 | **+5.0** | **+2.1** | **−1.0** | **−3.7** | **−3.6** |
| Dalarna (24.6) | −3.2 | +2.4 | **+3.5** | **+4.3** | **+1.9** | **−3.2** | **−6.6** | +3.1 | +1.5 | +1.3 | −0.2 | **−4.8** |
| Skåne (25.2) | **+18.8** | **−12.9** | **−6.6** | **−2.0** | +0.4 | **−5.1** | **+19.7** | **−4.0** | **−2.7** | −0.4 | +0.2 | **−5.3** |
| Halland (25.3) | **−6.8** | **−5.4** | **−3.6** | **−2.5** | **+4.1** | **+12.3** | **−11.0** | −0.4 | −0.5 | −0.9 | **+4.7** | **+9.9** |
| Blekinge (27.9) | +0.5 | **−9.2** | −2.7 | **+2.8** | **+2.2** | **−4.5** | +0.5 | +1.3 | **+7.9** | **+6.1** | +0.1 | **−4.8** |
| Södermanland (29.3) | +1.6 | **−14.9** | **−12.3** | **−6.0** | **+3.0** | **+11.8** | **+10.8** | −3.9 | −3.7 | −0.8 | **+4.1** | **+10.1** |
| Gävleborg (30.2) | no data | −1.2 | +0.4 | −3.0 | +0.4 | **+5.7** | no data | +4.6 | −5.9 | −0.8 | +1.5 | −1.7 |
| Östergötland (30.2) | +0.8 | **+1.9** | +1.2 | −0.9 | **−8.9** | **−4.1** | **+7.3** | **+4.9** | **+6.4** | +1.5 | **−5.2** | **−4.9** |
| Jämtland Härjedalen (32.4) | **−14.2** | −3.4 | **−6.8** | **+3.9** | **+15.7** | **+17.2** | **−8.6** | **−17.6** | **−9.2** | +0.6 | **+8.2** | **+14.2** |
| Norrbotten (38.0) | **−7.5** | **−14.4** | **−8.4** | +1.1 | **+8.1** | **+16.0** | **−5.9** | **−7.2** | −4.3 | −1.7 | **+11.3** | **+12.8** |
| Värmland (40.8) | +4.2 | +1.0 | −2.0 | **−5.3** | 0.0 | −0.8 | +3.5 | **+10.6** | **+7.6** | **−6.0** | **−5.0** | **−7.7** |
| Örebro (42.7) | −6.7 | **+8.7** | **+7.0** | **+7.7** | −1.6 | **−8.4** | **−7.0** | **+11.4** | **+4.5** | −0.8 | **−2.3** | **−12.6** |
| Västerbotten (45.9) | −12.5 | −1.3 | +2.3 | +2.6 | **+3.8** | **+7.5** | **−24.1** | −4.7 | **+7.3** | **+7.9** | **+5.5** | **+5.7** |
| **Shared stratum ARD component** | 0.0 | −2.5 | −1.1 | −0.2 | +0.7 | +0.7 | +1.3 | +1.4 | +1.6 | −0.2 | −0.2 | −1.3 |



**Figure S2.2a.** First visit. Q2. The stratum ARD modification component, $\gamma$, of each A-SD stratum in percentage points: The observed share minus the share expected if the region only shifted the level, its EAR (in brackets) plus the shared stratum ARD component. Where the shared component is positive, red means that the region widens the difference and blue that it narrows it, and where it is negative, the reverse. Bold: $|\gamma|$ beyond 1.96 standard errors (173 of 252). Dotted outline: Strata with fewer than 30 contacts. Source: Väntetider till specialiserad vård, Status: Genomförd, extracted 17 September 2026.

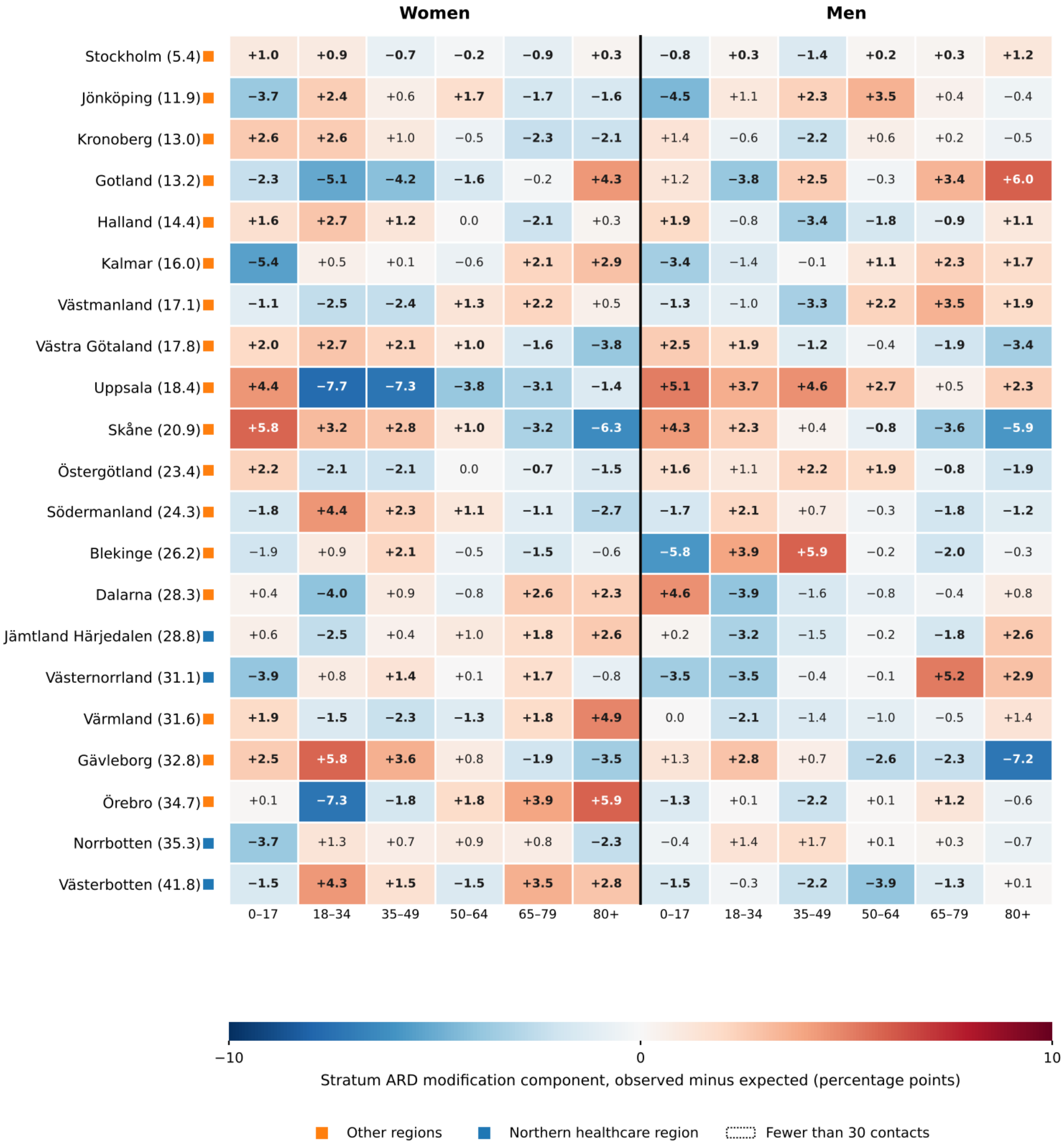


**Figure S2.2b.** Treatment. Q2. The stratum ARD modification component, $\gamma$, of each A-SD stratum in percentage points: The observed share minus the share expected if the region only shifted the level, its EAR (in brackets) plus the shared stratum ARD component. Where the shared component is positive, red means that the region widens the difference and blue that it narrows it, and where it is negative, the reverse. Bold: $|\gamma|$ beyond 1.96 standard errors (163 of 250). Dotted outline: Strata with fewer than 30 contacts. Source: Väntetider till specialiserad vård, Status: Genomförd, extracted 17 September 2026.

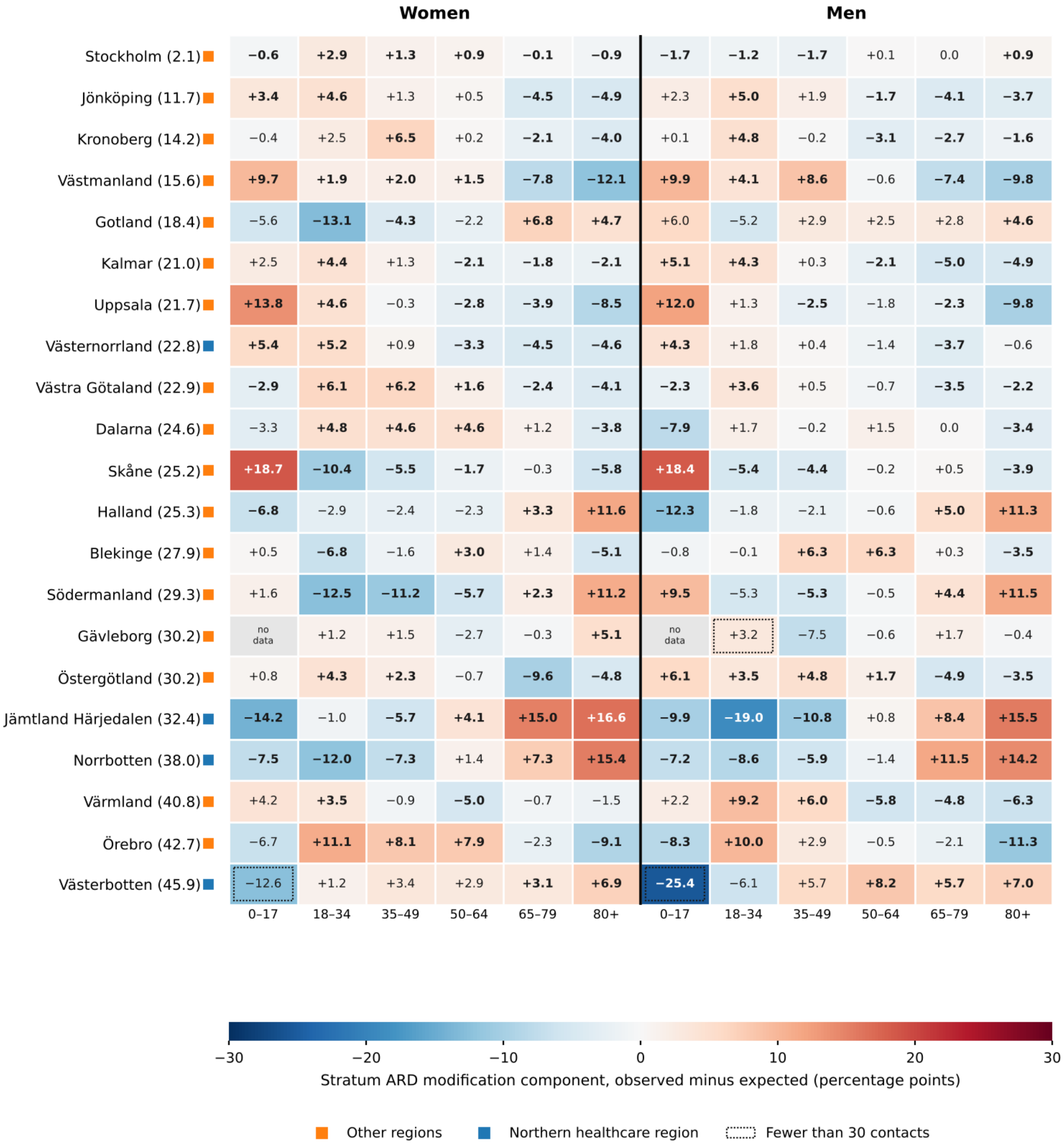


### Additional file 3. Sensitivity analyses

This file reports the handlings H2 to H6 of the masked treatment cells, the analysis with the patient-chosen long waits added to the case and the denominator (PC), and the intervals of the summary measures under the within-context bootstrap, the raw percentile intervals and the cluster bootstrap over regions. Every number comes from the locked results file of the analysis.

#### The versions of the analysis

**Masked cells.** The main analysis is complete case: The masked stratum-months are left out. The sensitivity analyses (H2, H3, H4, H5, H6, PC) are described with Table S3.1. The outcome First visit has no masked cell, so the handlings of the masked cells were not run for it.

**Patient-chosen long waits (PC).** The published statistics count the contacts with a patient-chosen wait over 90 days in a column of their own (Antal där patienten valt att vänta längre), outside both the long waits and the denominator. PC adds them to both, so that each counts as a long wait.

**First visit.** Over the versions of Table S3.1, the largest change of a measure of Table 3 of the main text from the main analysis was 2.2 percentage points, in the CCI under patient-chosen long waits added back. By version, the largest change was PC 2.2 percentage points (the CCI).

**Treatment.** Over the versions of Table S3.1, the largest change of a measure of Table 3 of the main text from the main analysis was 16.1 percentage points, in the CCI under H4 margins, high-risk strata first. By version, the largest change was H2 3.9 percentage points (the CMI), H3 7.9 percentage points (the CCI), H4 16.1 percentage points (the CCI), H5 1.3 percentage points (the CCI), H6 3.6 percentage points (G) and PC 2.9 percentage points (the CCI).

**Table S3.1.** Sensitivity analyses: The summary measures under the handlings of the masked cells and the other versions of the specification.

| Outcome | Version | N | K | Share (%) | VPC A-SD, crude | CCI, crude | VPC* A-SD, corrected | CCI*, corrected | coAUC A-SD | coAUC region | CCI | G | CMI |
|---|---|---|---|---|---|---|---|---|---|---|---|---|---|
| First visit | main analysis (complete case, H1) | 2,665,119 | 252 | 16.48 | 7.82 | 93.85 | 5.21 | 91.86 | 71.15 | 70.18 | 91.9 | 1.4 | 6.7 |
| First visit | patient-chosen long waits added back | 2,724,766 | 252 | 18.31 | 7.19 | 93.27 | 4.38 | 89.73 | 69.47 | 68.28 | 89.7 | 1.7 | 8.6 |
| Treatment | main analysis (complete case, H1) | 924,126 | 250 | 13.75 | 14.17 | 91.08 | 7.62 | 74.46 | 79.29 | 77.87 | 74.5 | 0.8 | 24.7 |
| Treatment | H2 margin allocation | 927,184 | 252 | 13.80 | 14.19 | 91.10 | 7.86 | 77.84 | 79.28 | 77.86 | 77.8 | 1.4 | 20.8 |
| Treatment | H3 margins, low-risk | 927,184 | 252 | 13.80 | 14.22 | 90.92 | 10.50 | 66.57 | 79.27 | 77.86 | 66.6 | 2.7 | 30.7 |

| Outcome | Version | N | K | Share (%) | VPC A-SD, crude | CCI, crude | VPC* A-SD, corrected | CCI*, corrected | coAUC A-SD | coAUC region | CCI | G | CMI |
|---|---|---|---|---|---|---|---|---|---|---|---|---|---|
| | strata first | | | | | | | | | | | | |
| Treatment | H4 margins, high-risk strata first | 927,184 | 252 | 13.80 | 14.31 | 90.32 | 9.35 | 58.39 | 79.34 | 77.86 | 58.4 | 1.4 | 40.2 |
| Treatment | H5 incomplete region-months dropped | 906,355 | 250 | 13.21 | 13.43 | 90.38 | 7.13 | 73.17 | 79.00 | 77.51 | 73.2 | 1.1 | 25.7 |
| Treatment | H6 the 8 regions with masking dropped | 854,939 | 156 | 12.06 | 12.66 | 90.18 | 7.12 | 72.81 | 78.99 | 77.43 | 72.8 | 4.4 | 22.8 |
| Treatment | patient-chosen long waits added back | 943,789 | 250 | 15.55 | 14.64 | 91.62 | 6.86 | 71.60 | 78.68 | 77.19 | 71.6 | 1.0 | 27.4 |

Main analysis = complete case (H1), the masked stratum-months left out. H2 = the masked contacts allocated to the cells of the region-month by iterative proportional fitting to the published margins. H3 and H4 = extreme allocations, low-risk or high-risk strata first. H5 = the region-months with masking dropped. H6 = the regions with masking dropped. PC = patient-chosen long waits added back. Outcomes without masked cells have no handling. N, contacts. For H2 to H4 the allocated contacts were rounded to whole contacts in each stratum, so N can differ from the published total. K, A-SD strata. VPC and CCI in %, crude and standardised (*) as in Table 3 of the main text. The changes from the main analysis and the estimates at full precision are in the locked results file (see Availability of data and materials in the main text).

#### Intervals

**Table S3.2.** The intervals of the summary measures: Within-context percentile intervals recentred on the estimate and truncated (used throughout), the raw percentile intervals, and the cluster bootstrap that resamples the regions.

| Outcome | Measure | Estimate | Within-context, recentred | Shift | Within-context, raw | Cluster bootstrap by region |
| --- | --- | --- | --- | --- | --- | --- |
| First visit | VPC A-SD strata, crude | 7.82 | 7.75 to 7.88 | 0.01 | 7.77 to 7.90 | 2.47 to 11.31 |
| First visit | VPC A-SD strata, standardised, corrected | 5.21 | 5.14 to 5.29 | 0.02 | 5.16 to 5.31 | 3.10 to 7.36 |
| First visit | VPC region, crude | 7.34 | 7.28 to 7.40 | 0.00 | 7.28 to 7.40 | 1.87 to 10.97 |
| First visit | VPC region, standardised, corrected | 4.79 | 4.72 to 4.87 | 0.00 | 4.72 to 4.87 | 2.64 to 6.95 |
| First visit | CCI, crude | 93.85 | 93.65 to 94.07 | −0.13 | 93.51 to 93.94 | 75.08 to 97.29 |
| First visit | CCI, standardised, corrected | 91.86 | 91.43 to 92.30 | −0.36 | 91.07 to 91.93 | 84.36 to 95.26 |
| First visit | coAUC, A-SD strata | 71.15 | 71.07 to 71.23 | 0.01 | 71.08 to 71.24 | 60.54 to 75.09 |
| First visit | coAUC, region level | 70.18 | 70.10 to 70.25 | 0.00 | 70.10 to 70.25 | 58.53 to 74.09 |
| First visit | CCI (decomposition) | 91.86 | 91.43 to 92.30 | −0.36 | 91.07 to 91.93 | 84.36 to 95.26 |
| First visit | G (decomposition) | 1.44 | 1.25 to 1.64 | 0.02 | 1.26 to 1.66 | 0.78 to 4.34 |
| First visit | CMI (decomposition) | 6.69 | 6.30 to 7.10 | 0.35 | 6.64 to 7.45 | 3.75 to 11.82 |
| Treatment | VPC A-SD strata, crude | 14.17 | 14.03 to 14.31 | 0.04 | 14.07 to 14.35 | 3.49 to 19.66 |
| Treatment | VPC A-SD strata, standardised, corrected | 7.62 | 7.34 to 7.91 | 0.23 | 7.57 to 8.14 | 4.45 to 11.07 |
| Treatment | VPC region, crude | 12.91 | 12.78 to 13.03 | 0.00 | 12.78 to 13.03 | 2.13 to 18.65 |

| Outcome | Measure | Estimate | Within-context, recentred | Shift | Within-context, raw | Cluster bootstrap by region |
|---|---|---|---|---|---|---|
| Treatment | VPC region, standardised, corrected | 5.68 | 5.38 to 6.00 | 0.01 | 5.39 to 6.02 | 2.61 to 9.22 |
| Treatment | CCI, crude | 91.08 | 90.70 to 91.46 | −0.24 | 90.46 to 91.22 | 56.65 to 95.98 |
| Treatment | CCI, standardised, corrected | 74.46 | 70.86 to 77.64 | −1.99 | 68.88 to 75.65 | 55.05 to 84.64 |
| Treatment | coAUC, A-SD strata | 79.29 | 79.17 to 79.40 | 0.03 | 79.21 to 79.43 | 61.30 to 83.78 |
| Treatment | coAUC, region level | 77.87 | 77.76 to 77.98 | 0.00 | 77.76 to 77.98 | 57.71 to 82.61 |
| Treatment | CCI (decomposition) | 74.46 | 70.86 to 77.64 | −1.99 | 68.88 to 75.65 | 55.05 to 84.64 |
| Treatment | G (decomposition) | 0.82 | 0.41 to 1.31 | 0.10 | 0.52 to 1.41 | 0.54 to 7.07 |
| Treatment | CMI (decomposition) | 24.72 | 21.60 to 28.30 | 1.88 | 23.48 to 30.18 | 13.56 to 41.33 |

B = 2,000 replicates, seed 2026. Shift = mean of the replicates minus the estimate. The cluster bootstrap treats the regions as exchangeable draws, the assumption that Simple-Means MAIHDA declines, and is shown for comparison only (S2 Text of the ESS preprint, B.6). Values in percent.

#### Additional file 4. Comparison with random-effects MAIHDA

Binomial random-intercept logistic models were fitted to the stratum tables with lme4 in R, with adaptive quadrature and no covariates: One with a random intercept for each A-SD stratum and one with a random intercept for each region. Their predicted shares are compared with the simple means of the main analysis. Every number comes from the locked results file of the analysis.

Rated with the latent-scale bands of Table 1 of the main text, the intraclass correlation of the A-SD strata was 10.6% (moderate) for first visits and 18.3% (moderate) for treatments, and that of the regions 9.8% (small) and 17.3% (moderate).

**Table S4.1.** Simple-means against random-effects MAIHDA, A-SD strata. First visit and Treatment.

| Measure | First visit, simple means | First visit, random effects | Treatment, simple means | Treatment, random effects |
|---|---|---|---|---|
| Contacts | 2,665,119 | | 924,126 | |
| Overall share (%) | 16.5 | | 13.8 | |
| *Random-effects model, logit scale* | | | | |
| Variance between strata | | 0.389 | | 0.736 |

| **Measure** | **First visit, simple means** | **First visit, random effects** | **Treatment, simple means** | **Treatment, random effects** |
|---|---|---|---|---|
| Intraclass correlation (%) | | 10.6 | | 18.3 |
| *General contextual effect, probability scale (%)* | | | | |
| VPC A-SD strata, crude | 7.82 | | 14.17 | |
| VPC* A-SD strata, uncorrected | 5.24 | | 7.85 | |
| VPC* A-SD strata, corrected | 5.21 | | 7.62 | |
| VPC, random effects (simulation) | | 6.34 | | 11.63 |
| *Stratum predictions (A-SD strata)* | | | | |
| Lowest predicted share (%) | 3.95 | 3.95 | 1.49 | 1.54 |
| Highest predicted share (%) | 46.24 | 46.21 | 54.08 | 53.77 |
| Range of the predictions (percentage points) | 42.29 | 42.25 | 52.59 | 52.24 |
| Range compression, random effects as % of simple means | | 99.9 | | 99.3 |
| SD of the predictions (percentage points) | 9.67 | 9.64 | 12.28 | 12.15 |
| Mean absolute attenuation (percentage points) | | 0.03 | | 0.13 |
| Largest absolute attenuation (percentage points), size of the stratum | | 0.17 (n = 1,309) | | 2.94 (n = 18) |
| *Discrimination and classification* | | | | |
| coAUC, A-SD strata (%) | 71.15 | 71.15 | 79.29 | 79.29 |
| Strata classified as high risk | 176 | 176 | 217 | 218 |
| Sensitivity (%) | 76.1 | 76.1 | 88.1 | 88.1 |
| Specificity (%) | 55.2 | 55.2 | 60.0 | 60.0 |
| Positive predictive value (%) | 25.1 | 25.1 | 26.0 | 26.0 |
| False negatives (contacts) | 104,761 | 104,761 | 15,105 | 15,100 |

Random-effects model: Logistic regression with a random intercept per A-SD stratum, no covariates, adaptive quadrature (R 4.3.3, lme4), fitted to the stratum table in binomial form. VPC = variance partition coefficient on the probability scale. VPC* = standardised VPC. For the random-effects model the VPC is obtained by simulation (Goldstein, Browne and Rasbash, method B). Range compression = range of the shrunken predictions as a share of the range of the observed shares. Absolute attenuation = the absolute difference of the observed and the shrunken share of a stratum. Classification at the overall share. SD = standard deviation.

**Table S4.2.** Simple-means against random-effects MAIHDA, regions. First visit and Treatment.

| Measure | First visit, simple means | First visit, random effects | Treatment, simple means | Treatment, random effects |
| --- | --- | --- | --- | --- |
| Regions (n) | 21 | 21 | 21 | 21 |
| Variance between regions, logit scale | | 0.358 | | 0.689 |
| Intraclass correlation, latent scale (%) | | 9.8 | | 17.3 |
| VPC, random effects (simulation) (%) | | 5.85 | | 11.03 |
| Lowest predicted share (%) | 5.28 | 5.28 | 2.13 | 2.13 |
| Highest predicted share (%) | 41.92 | 41.92 | 50.72 | 50.70 |
| Range of the predictions (percentage points) | 36.64 | 36.64 | 48.60 | 48.57 |
| Range compression, random effects as % of simple means | | 100.0 | | 100.0 |
| SD of the predictions (percentage points) | 9.56 | 9.56 | 12.23 | 12.22 |
| Mean absolute attenuation (percentage points) | | 0.00 | | 0.01 |
| Largest absolute attenuation (percentage points), size of the region | | 0.01 (n = 27,229) | | 0.02 (n = 7,949) |
| coAUC, region (%) | 70.18 | 70.18 | 77.87 | 77.87 |
| Regions classified as high risk | 15 | 15 | 17 | 17 |
| Sensitivity (%) | 81.3 | 81.3 | 86.6 | 86.6 |
| Specificity (%) | 48.2 | 48.2 | 60.7 | 60.7 |
| Positive predictive value (%) | 23.7 | 23.7 | 26.0 | 26.0 |
| False negatives (contacts) | 82,066 | 82,066 | 17,020 | 17,020 |

Random-effects model: Logistic regression with a random intercept per region, no covariates, adaptive quadrature (R 4.3.3, lme4), fitted to the stratum table in binomial form. VPC = variance partition coefficient on the probability scale, obtained by simulation (Goldstein, Browne and Rasbash, method B). Range compression = range of the shrunken predictions as a share of the range of the observed shares. Absolute attenuation = the absolute difference of the observed and the shrunken share of a region. Classification at the overall share. SD = standard deviation.

**Figure S4.1.** Observed stratum shares (simple means, black) and shrunken predictions of the random-effects MAIHDA (orange) of the A-SD strata, ordered by the shrunken prediction. Each vertical segment joins the values of a stratum. Hollow markers: Strata with fewer than 30 contacts. Dashed line: The overall share, the threshold of the classification. Source: Väntetider till specialiserad vård, Status: Genomförd, extracted 17 September 2026.

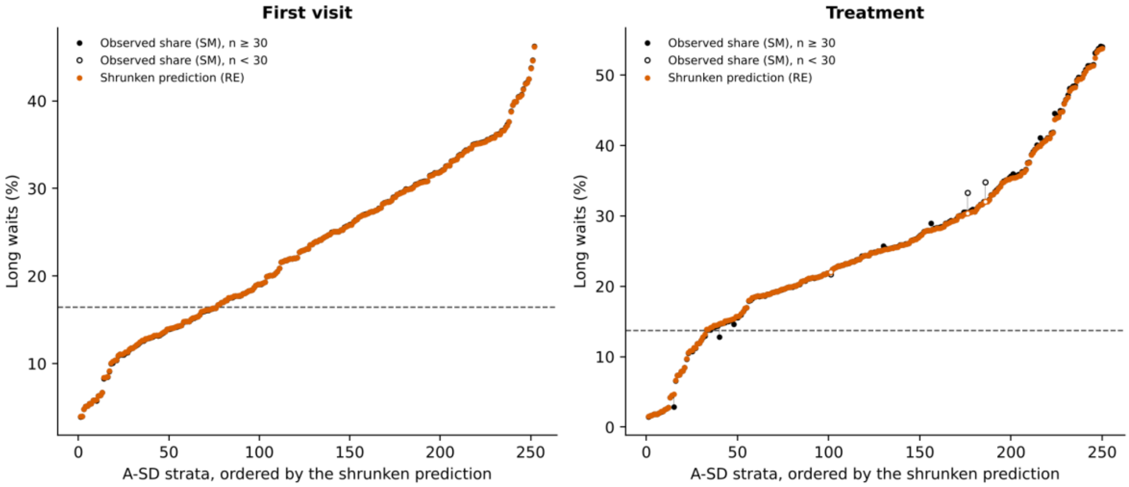



Reference: Goldstein H, Browne W, Rasbash J. Partitioning variation in multilevel models. Understanding Statistics. 2002;1(4):223-31.


#### Additional file 5. Report sheet

The report sheet as smaihda-hub v1.6.0 delivered it (PDF). Its footnote on the treatment strata without reported contacts does not fit on the first page and prints alone on a page of its own, a defect of the release that is recorded for the next release of the hub. Every value of the sheet was written by the hub from the locked results file and checked against it.

### Long waits in Swedish specialised care by region, sex and age

Contacts in the 21 regions, July 2025 to July 2026. A long wait is a contact completed after more than 90 days, the limit of the care guarantee. Strata are the combinations of region, sex and age.

#### How much do region, sex and age matter for long waits?

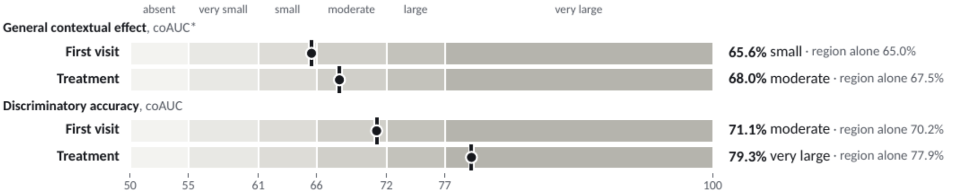


coAUC* gives every stratum the same size and shows how strongly region, sex and age structure the share of long waits. coAUC counts contacts and shows how well region, sex and age identify the long waits. Both run from 50% (no separation) to 100% (complete separation). Region alone: the same measure with the region as the only context.

#### Where are long waits common?

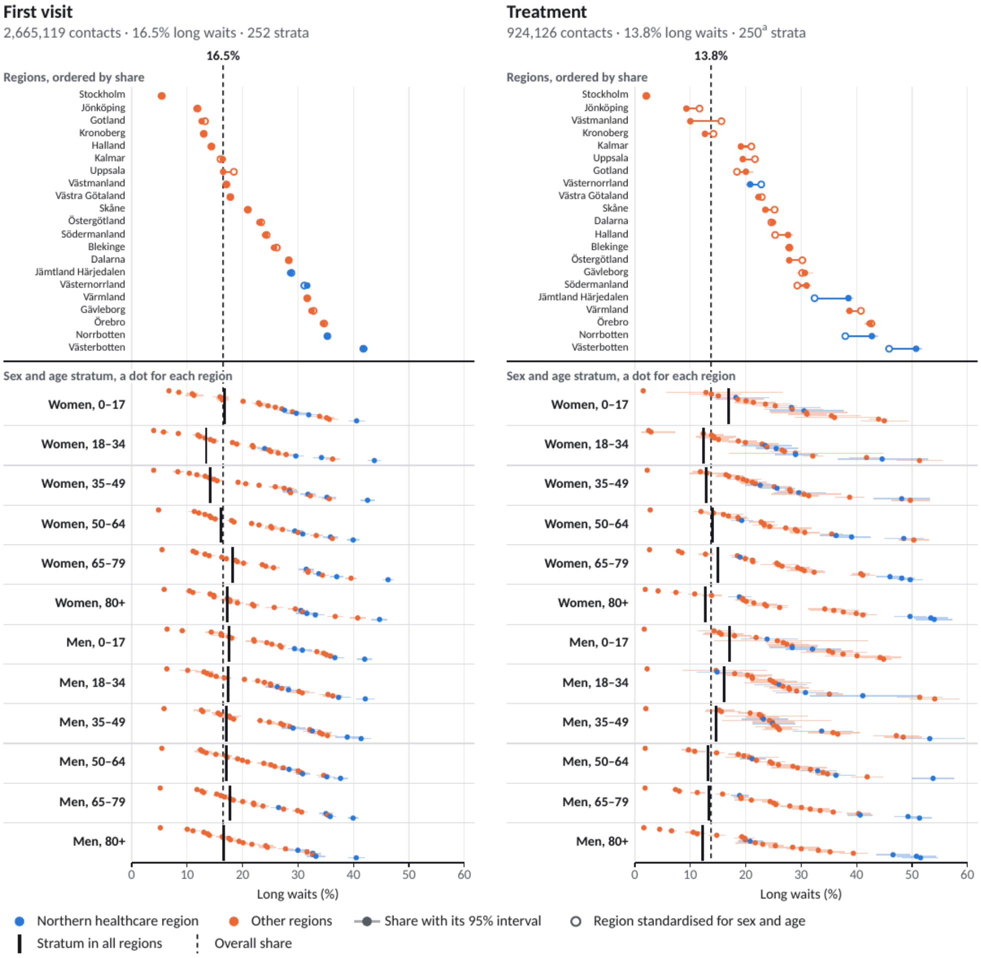


Share of long waits by region and by sex and age. Top of each panel: the regions ordered by their share, crude (filled dot) and standardised for sex and age (open dot). Below: the share in each stratum of sex and age, a dot for each region (strata with at least 30 contacts), and the share of the stratum in all regions.

[a] Treatment has 2 strata without reported contacts, since their cells were masked or zero in every month. They are left out.

Long waits in Swedish specialised care by region, sex and age: questions and answers

| Question | First visit | Treatment | Measure |
| --- | --- | --- | --- |
| Q1<br>**How common are long waits, and where?** | The overall share of long waits was 16.5%. By region the share ranged from 5.3% in Stockholm to 41.9% in Västerbotten, and by sex and age from 13.4% (women aged 18–34) to 18.1% (women aged 65–79). | The overall share of long waits was 13.8%. By region the share ranged from 2.1% in Stockholm to 50.7% in Västerbotten, and by sex and age from 12.2% (men aged 80 and over) to 17.1% (men aged 0–17). | Crude share of long waits |
| Q2<br>**Is the pattern of sex and age the same in every region?** | In 173 of 252 strata the difference by sex and age in the region departed from the shared difference by more than 1.96 standard errors, against 12.6 expected by chance. The departures were largest for women aged 18–34. | In 163 of 250 strata the difference by sex and age in the region departed from the shared difference by more than 1.96 standard errors, against 12.5 expected by chance. The departures were largest for men aged 0–17. | Stratum ARD modification components ($\gamma$) beyond 1.96 SE. Stratum with the largest mean squared $\gamma$ |
| Q3<br>**How much of the heterogeneity between contacts is structured by the region and the strata of sex and age?** | Contextual structuring was small: coAUC* 65.6% for the strata and 65.0% for the region alone. The strata held 5.2% of the variance between contacts (VPC*). | Contextual structuring was moderate: coAUC* 68.0% for the strata and 67.5% for the region alone. The strata held 7.6% of the variance between contacts (VPC*). | General contextual effect: coAUC*, VPC* |
| Q4<br>**Where do the differences between strata lie?** | The largest share of the differences between strata lay between regions (91.9%). The other shares lay in a pattern of sex and age common to all regions (1.4%) and in patterns of sex and age specific to each region (6.7%). | The largest share of the differences between strata lay between regions (74.5%). The other shares lay in a pattern of sex and age common to all regions (0.8%) and in patterns of sex and age specific to each region (24.7%). | Shares of the variance between strata: CCI, G, CMI |
| Q5<br>**How well are long waits classified by the region and the strata of sex and age?** | Discriminatory accuracy was moderate for the strata (coAUC 71.1%) and for the region alone (coAUC 70.2%). | Discriminatory accuracy was very large for the strata (coAUC 79.3%) and for the region alone (coAUC 77.9%). | Discriminatory accuracy: coAUC |
| Q6<br>**What would be reached, and what would be left out, by a strategy directed at the high-risk strata?** | High-risk strata, at or above the overall share, held 49.9% of contacts and 76.1% of long waits. The other 23.9% of long waits were in strata below the overall share. | High-risk strata, at or above the overall share, held 46.6% of contacts and 88.1% of long waits. The other 11.9% of long waits were in strata below the overall share. | Classification at the overall share: sensitivity, false negatives |

Data: Väntetider till specialiserad vård, Status: Genomförd, extract of 17 September 2026, 13 months pooled, licence CC0 1.0. The unit is the completed care contact, so a person with several contacts counts once per contact. Long wait is the inverse of the published indicator, which reports the share completed within 90 days. Cells masked for small numbers and region-months not reported are left out (complete case). First visit: no cells were masked and 3 region-months were not reported. Treatment: 3,059 contacts (0.33%) were masked and 2 region-months were not reported. Known breaks in the reporting: From September 2025, in Södermanland: new record system. From October 2025, in Dalarna: new record system. From November 2025, in Blekinge: new record system. The counts are of contacts, not of persons.

Method: Simple-Means MAIHDA, smaihda v1.10.0. coAUC* gives every stratum the same size and rates the general contextual effect. coAUC counts contacts and rates the discriminatory accuracy. Both are rated by the bands absent, very small, small, moderate, large and very large, an approximate guide. Overall share: the share of long waits among all contacts of the outcome. The 95% intervals of every measure are given in the full report.

Analysis SDB-20261208-vt-specialised, smaihda-hub 1.6.0, results locked 2026-12-08.
